# Recombinant zoster vaccine and the risk of epilepsy in older adults

**DOI:** 10.64898/2026.12.09.26369918

**Authors:** Anton Schmick, Kai-Michael Schubert, Miranda Stattmann, Katharina Schuler, Carolina Ferreira-Atuesta, Ralf J. Ludwig, Philip Curman, Marian Galovic

## Abstract

The United States replaced the live zoster vaccine with the recombinant vaccine in 2017. Natural experiments of this transition have associated the recombinant vaccine with less dementia and cardiovascular disease, both risk factors for late-onset epilepsy. Using US electronic health records, we compare seven-year epilepsy incidence between adults aged ≥60 years vaccinated with the recombinant vaccine in its first season and matched adults vaccinated with the live vaccine a year earlier. Recipients of the recombinant vaccine had a 12% lower hazard of a new epilepsy diagnosis. Sensitivity analyses addressing vaccine coding, calendar trends and early-vaccinee selection pointed in the same direction, although the association attenuated in some. Two live-vaccine seasons also differed by a similar margin, so part of this difference may reflect the reference season. These findings suggest that the recombinant vaccine may protect against epilepsy, by reducing risk factors or modulating epileptogenesis, which needs confirmation in prospective studies.

## Introduction

Epilepsy is most prevalent in older people,[1,2] in whom its incidence rises again after about 60 years of age.[3,4] In this age group, stroke, neurodegenerative disease, head injury, tumours and other acquired brain disorders account for much of the risk.[3,5] Late-onset epilepsy (LOE) is associated with higher morbidity and mortality. Most older people with newly diagnosed epilepsy become seizure-free on a single antiseizure medication,[6] but treatment is complicated by age-related physiological changes, comorbidities and interactions with medication for coexisting conditions.[2] LOE may also be a prodromal sign of dementia.[7] Identifying modifiable risk factors to reduce the risk and burden of LOE is therefore valuable.

Recent studies have reported that viral infections such as herpes zoster are associated with a higher risk of neurological outcomes, including stroke,[8] the commonest cause of LOE,[5] and that vaccination against herpes zoster may reduce this risk.[9,10]

Two vaccines against herpes zoster have been used in the United States, the live attenuated vaccine (ZVL) and the adjuvanted recombinant subunit vaccine (RZV), which showed high efficacy against herpes zoster in phase 3 trials.[11,12] The US Food and Drug Administration approved RZV in October 2017, and the Advisory Committee on Immunization Practices recommended it in preference to ZVL,[13] so most zoster vaccinations before the transition were ZVL and most after it were RZV. This calendar discontinuity has been used as a natural experiment, with a lower risk of dementia[14] and of cardiovascular events[15] reported after vaccination in the recombinant era. Cohort and natural-experiment studies with other designs have also associated zoster vaccination with lower dementia risk.[16–18]

Because cerebrovascular disease and dementia are major causes of LOE,[3,5] we hypothesised that the switch to the recombinant vaccine might also be followed by a lower incidence of seizures and epilepsy. Here, we compared first recorded epilepsy diagnoses between adults vaccinated in the first RZV season and adults vaccinated in the equivalent months of the preceding ZVL season. Cerebral infarction and dementia or delirium were secondary outcomes, because both have been associated with zoster vaccination[9,14,16,17,19] and both predispose to epilepsy.[3,5] Because a calendar-era contrast is vulnerable to secular trends and to healthy-vaccinee bias, we tested alternative explanations with control outcomes, a secular-trend control cohort, comparisons between seasons with the same vaccine and sensitivity analyses of adjustment, exposure coding, outcome definition and timing.

## Results

### Study population

To confirm that the vaccine type changed between the two periods, we counted adults aged 60 years or older in a US electronic health record network who received a zoster vaccination in April–September of each year recorded with a procedure code naming the vaccine type, recombinant or live attenuated. The recombinant vaccine accounted for 0.05% of these patients in 2017 (10 of 19,063), 91.1% in 2018 (29,525 of 32,406) and more than 99% from 2019 onward (Fig. 1a,b). In the study cohorts, most patients also had a record that named the product, either this procedure code or a medication record of the vaccine’s active ingredient (RxNorm; Methods). In a later count, a record of the recombinant vaccine in the index season was present for 95.1% of the 2018 cohort (132,499 of 139,357), and a record of the live vaccine for 95.8% of the 2017 cohort (54,775 of 57,177).

**Figure 1.**
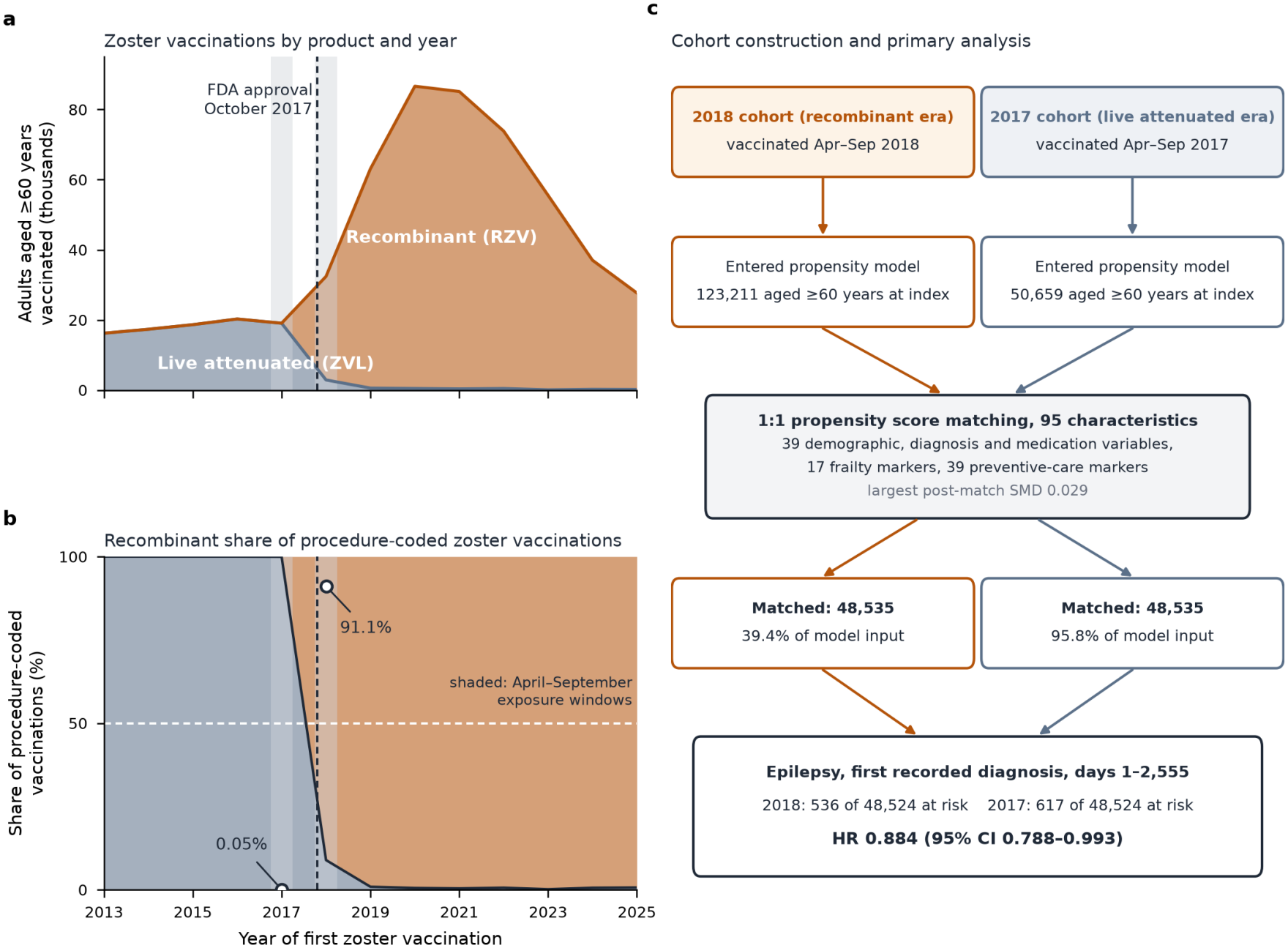
The zoster-vaccine transition and cohort construction a, Number of adults aged at least 60 years in the TriNetX US Collaborative Network with a first record of a live attenuated (CPT 90736, lower band) or recombinant (CPT 90750, upper band) zoster vaccination in each calendar year; the combined height is all procedure-coded zoster vaccinations that year. b, The same data as each product’s share of all procedure-coded zoster vaccinations; the dashed horizontal line marks 50%. In both panels the dashed vertical line marks FDA approval of RZV in October 2017, and the shaded columns mark the calendar years containing the April to September exposure windows. The recombinant share rose from 0.05% in 2017 to 91.1% in 2018 and exceeded 99% from 2019 onward. c, Cohort construction and flow of the primary analysis: 123,211 and 50,659 patients entered the propensity model, matching on 95 characteristics yielded 48,535 patients per cohort (39.4% and 95.8% of the respective inputs), and the epilepsy risk set included 48,524 patients in each cohort, with 536 and 617 events. Panels a and b count procedure codes only; in the study cohorts, a procedure code or a medication record of the vaccine’s RxNorm ingredient named the product in the index season for 95.1% of the 2018 and 95.8% of the 2017 cohort (Methods). Counts were obtained from platform cohort queries; no patient-level data were exported. CI, confidence interval; CPT, Current Procedural Terminology; FDA, US Food and Drug Administration; HR, hazard ratio; RZV, recombinant zoster vaccine; SMD, standardized mean difference; ZVL, live attenuated zoster vaccine.

In total, 123,211 adults vaccinated in April–September 2018 and 50,659 vaccinated in April–September 2017 entered propensity score matching on 95 characteristics (Methods and Supplementary Table 1). Before matching, the 2018 cohort was older (mean age 69.1 versus 65.3 years; standardized mean difference [SMD] 0.64). It had also more often received pneumococcal conjugate vaccination (36.8% versus 23.6%; SMD 0.29), and it had more recorded frailty markers and more preventive-care contact (Supplementary Table 2).

Matching produced 48,535 pairs, retaining 39.4% of the 2018 cohort and 95.8% of the 2017 cohort (Fig. 1c), so the matched population mainly reflects the 2017 cohort. After matching, mean age was 65.5 years in both cohorts, and no matching characteristic had an SMD above 0.03 (Table 1 and Supplementary Table 2). Median follow-up was 2,555 days in both cohorts, with a mean of 2,298.0 days in the 2018 cohort and 2,335.4 days in the 2017 cohort. Further characteristics of the matched population are given in the Supplementary Results.

**Table 1.** Selected characteristics before and after propensity score matching in the primary analysis. Before matching the cohorts comprised 123,211 patients vaccinated in 2018 and 50,659 in 2017; after matching, 48,535 per cohort. Of the 107 characteristics displayed by the platform, 95 entered the propensity model. Every characteristic reached an absolute standardized mean difference below 0.10 after matching except a zoster-vaccine record before index, a displayed characteristic not included in matching that the exclusion should have removed (0.7% versus 0.1%; SMD 0.105). Among the characteristics entering the model the largest post-match SMD was 0.029. The complete balance table for all 107 characteristics is given in Supplementary Table 2. **Abbreviations:** SD, standard deviation; SMD, standardized mean difference.

| **Characteristic** | **2018, before** | **2017, before** | **SMD before** | **2018, after** | **2017, after** | **SMD after** |
|---|---|---|---|---|---|---|
| Age at index, years (mean ± SD) | 69.1 ± 6.3 | 65.3 ± 5.5 | 0.643 | 65.5 ± 5.3 | 65.5 ± 5.6 | 0.003 |
| White | 82.4% | 76.7% | 0.143 | 77.9% | 78.1% | 0.005 |
| Black or African American | 6.4% | 12.3% | 0.203 | 10.9% | 10.8% | 0.002 |
| Not Hispanic or Latino | 88.0% | 84.8% | 0.093 | 85.2% | 85.3% | 0.001 |
| Hispanic or Latino | 3.5% | 5.4% | 0.094 | 5.2% | 5.1% | 0.006 |
| Essential hypertension | 47.6% | 43.4% | 0.085 | 42.5% | 43.0% | 0.009 |
| Chronic ischaemic heart disease | 12.5% | 9.4% | 0.097 | 9.6% | 9.5% | 0.003 |
| Atrial fibrillation or flutter | 6.7% | 4.5% | 0.095 | 4.5% | 4.6% | 0.005 |
| Transient cerebral ischaemic attack | 2.2% | 1.7% | 0.038 | 1.6% | 1.7% | 0.006 |
| Antidepressants | 22.5% | 19.3% | 0.081 | 18.7% | 19.3% | 0.014 |
| Influenza vaccination | 53.4% | 51.6% | 0.038 | 51.6% | 51.3% | 0.005 |
| Pneumococcal conjugate vaccination | 36.8% | 23.6% | 0.291 | 24.7% | 24.3% | 0.008 |
| Zoster-vaccine record before index* | 0.3% | 0.1% | 0.058 | 0.7% | 0.1% | 0.105 |

\*Zoster-vaccine record before index (CVX 188, including its RxNorm children), displayed in the TriNetX balance table but not included among the 95 matching characteristics. Prior zoster vaccination was an exclusion criterion over the same window (Methods and Supplementary Table 12).

### Newly recorded epilepsy

A first epilepsy diagnosis (International Classification of Diseases, Tenth Revision, Clinical Modification [ICD-10-CM] G40) was recorded in 536 of 48,524 at-risk patients in the 2018 cohort and 617 of 48,524 in the 2017 cohort over seven years (1.10% versus 1.27%; hazard ratio [HR] 0.88; 95% confidence interval [CI] 0.79–0.99; Table 2 and Fig. 2a). The absolute risk difference at seven years was −0.17 percentage points (95% CI −0.30 to −0.03). For the broader outcome of epilepsy or seizures (G40 or R56), the HR was 0.94 (95% CI 0.86–1.02).

**Figure 2.**
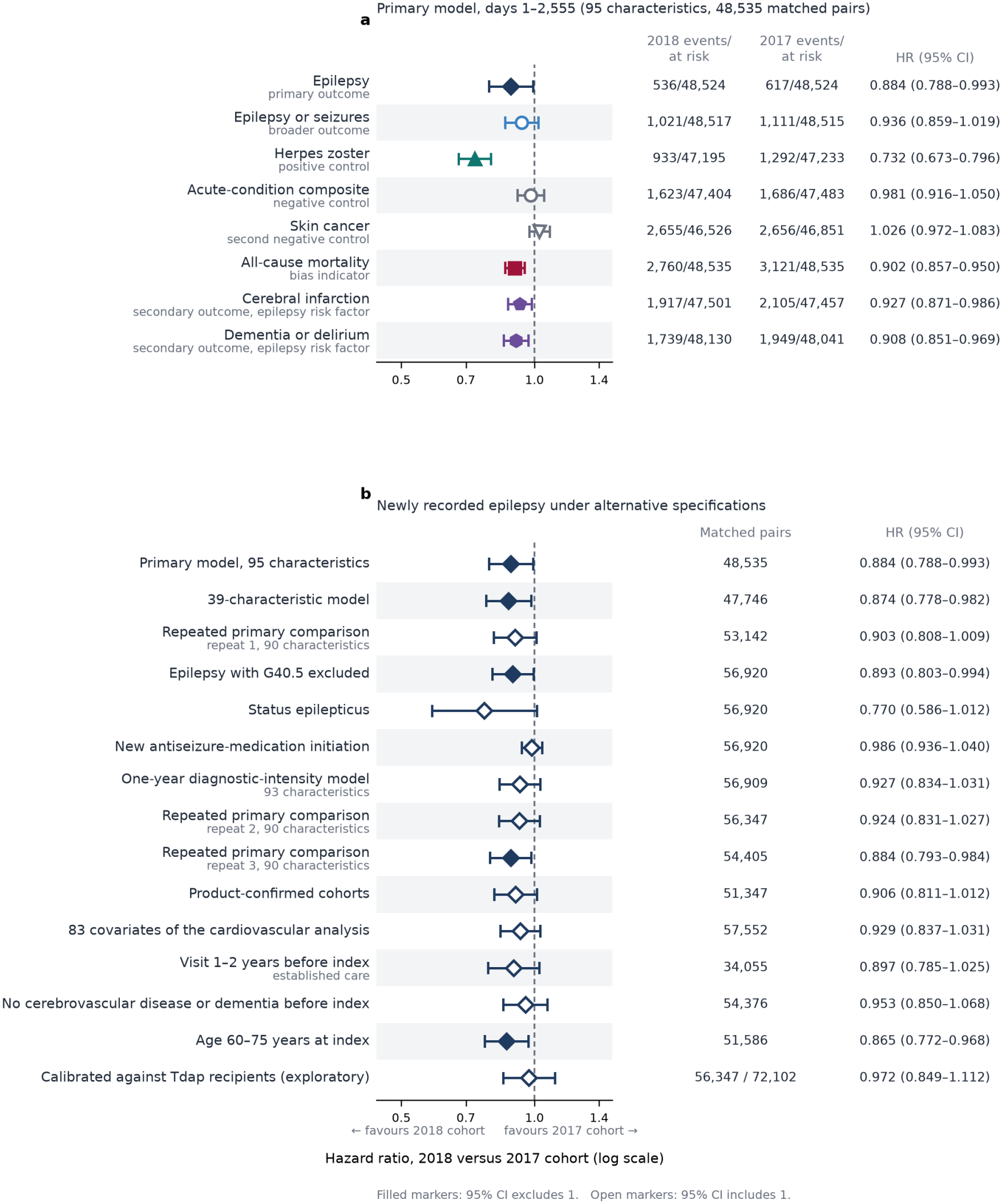
Newly recorded epilepsy and control, secondary and bias-indicator outcomes, with sensitivity estimates for epilepsy. **a**, Hazard ratios (HRs) with 95% confidence intervals (CIs) from day 1 through day 2,555 in the primary model (95 characteristics, 48,535 matched pairs), with event counts and at-risk denominators; skin cancer is the second negative control, all-cause mortality the bias indicator, and cerebral infarction and dementia or delirium secondary outcomes that predispose to epilepsy. b, HRs for newly recorded epilepsy under alternative specifications, with the number of matched pairs: the primary and 39-characteristic models; and secondary analyses with 90 of the 95 characteristics (93 in the diagnostic-intensity model), comprising three repeats of the primary comparison, alternative outcome definitions, the diagnostic-intensity model, the product-confirmed cohorts, the 83 covariates of the cardiovascular analysis, three restrictions addressing selection and the exploratory calibration against Tdap recipients. The platform re-matched the cohorts at each later run, so matched pairs differ between rows. Filled markers indicate a 95% CI that excludes 1; estimates below 1 favour the 2018 cohort. Values are given in Table 2 and Supplementary Tables 4, 6 and 11.

**Table 2.** Primary model: outcomes from day 1 through day 2,555 in the 95-characteristic matched cohorts.

| **Outcome** | **2018 events/at risk** | **2017 events/at risk** | **Risk ratio (95% CI)** | **Hazard ratio (95% CI)** |
|---|---|---|---|---|
| Epilepsy | 536/48,524 | 617/48,524 | 0.869 (0.774–0.975) | 0.884 (0.788–0.993) |
| Epilepsy or seizures | 1,021/48,517 | 1,111/48,515 | 0.919 (0.845–1.000) | 0.936 (0.859–1.019) |
| Epilepsy or death | 3,184/48,421 | 3,606/48,414 | 0.883 (0.843–0.924) | 0.900 (0.858–0.944) |
| Herpes zoster (positive control) | 933/47,195 | 1,292/47,233 | 0.723 (0.665–0.785) | 0.732 (0.673–0.796) |
| Acute-condition composite (negative control) | 1,623/47,404 | 1,686/47,483 | 0.964 (0.902–1.031) | 0.981 (0.916–1.050) |
| All-cause mortality | 2,760/48,535 | 3,121/48,535 | 0.884 (0.842–0.929) | 0.902 (0.857–0.950) |
| Cerebral infarction | 1,917/47,501 | 2,105/47,457 | 0.910 (0.856–0.967) | 0.927 (0.871–0.986) |
| Dementia or delirium | 1,739/48,130 | 1,949/48,041 | 0.891 (0.836–0.949) | 0.908 (0.851–0.969) |
| Skin cancer (second negative control) | 2,655/46,526 | 2,656/46,851 | 1.007 (0.955–1.061) | 1.026 (0.972–1.083) |

At-risk denominators vary because patients with the respective outcome before the analysis window were excluded, except for death. ICD-10-CM codes for each outcome are given in Methods. Skin cancer is the second negative control. Proportional-hazards tests did not detect departures for any outcome; the smallest P value was 0.142. Estimates from the 39-, 56- and 78-characteristic models are given in Supplementary Table 4.
**Abbreviations:** CI, confidence interval.

### Control and secondary outcomes

Control outcomes and all-cause mortality were analysed to judge whether the cohorts differed in ways unrelated to the vaccine. Herpes zoster, the positive control, was less frequent in the 2018 cohort (933 versus 1,292 events; HR 0.73; 95% CI 0.67–0.80). The acute-condition negative control (HR 0.98; 95% CI 0.92–1.05) and skin cancer, the second negative control (HR 1.03; 95% CI 0.97–1.08), were close to unity (Table 2 and Fig. 2a). All-cause mortality, prespecified as an indicator of residual confounding, was also lower in the 2018 cohort (HR 0.90; 95% CI 0.86–0.95), as were cerebral infarction (HR 0.93; 95% CI 0.87–0.99) and dementia or delirium (HR 0.91; 95% CI 0.85–0.97), the two secondary outcomes that predispose to epilepsy. The epilepsy and mortality HRs were of similar size (ratio of the HRs 0.98; approximately 0.86–1.11). Proportional-hazards tests did not detect departures for any outcome in the primary model (smallest P=0.14).

Analysed separately (Methods), dementia (F01–F03 or G30) had an HR of 0.88 (95% CI 0.82–0.94) and delirium (F05) an HR of 0.89 (95% CI 0.79–0.99) over the full follow-up, and 0.92 (95% CI 0.85–1.00) and 0.84 (95% CI 0.73–0.97) with follow-up from day 366 (Supplementary Tables 6 and 11). Of nine additional negative-control outcomes (44,370 pairs), eight had intervals including 1, and diverticular disease had an HR of 0.97 with an upper limit just below 1 (95% CI 0.93–1.00). All six surveillance probes, including skin cancer (HR 1.04; 95% CI 0.98–1.10), had intervals including 1 (Supplementary Table 3).

### Sensitivity analyses

To test whether the estimate depended on the propensity model, the model was varied, and the analysis was repeated on later network data. Across the four propensity models, from the 39-characteristic model to the primary model, the epilepsy HR ranged from 0.87 to 0.90 (Supplementary Table 4). The platform re-matches the cohorts against current network data at every run (Methods). Repeated three times on later data with 90 of the 95 characteristics, the primary comparison gave epilepsy HRs of 0.90 (95% CI 0.81–1.01; 53,142 pairs), 0.92 (95% CI 0.83–1.03; 56,347 pairs) and 0.88 (95% CI 0.79–0.98; 54,405 pairs; Fig. 2b and Supplementary Tables 6 and 11). Matched instead on the 83 covariates of the cardiovascular analysis in the same network,[15] the cohorts gave an epilepsy HR of 0.93 (95% CI 0.84–1.03; 57,552 pairs).

To test whether the result depended on how vaccination was recorded, both cohorts were restricted to patients with a record of the expected product in the index season, the procedure code or the RxNorm ingredient of the recombinant vaccine in 2018 and of the live vaccine in 2017. In these cohorts (51,347 pairs), the epilepsy HR was 0.91 (95% CI 0.81–1.01), against 0.88 (95% CI 0.79–0.98) in the same-day analysis of the full cohorts, and mortality was lower in the 2018 cohort to a similar degree (HR 0.89; 95% CI 0.85– 0.93). In a cohort count, 3,789 of 59,394 patients meeting the 2017 definition (6.4%) had a recombinant-vaccine procedure code recorded on or after October 1, 2017, a lower bound because later recombinant vaccination recorded without that code is not counted. Cohorts stratified by the presence of the procedure code are reported in the Supplementary Results.

To test whether the association depended on the outcome definition, alternative definitions were analysed (Supplementary Table 6). The association was similar with seizures related to external causes (G40.5) excluded from the outcome (HR 0.89; 95% CI 0.80–0.99), numerically larger for status epilepticus (HR 0.77; 95% CI 0.59–1.01; 90 versus 119 events) and not detected for new antiseizure-medication initiation (HR 0.99; 95% CI 0.94– 1.04). Of diagnostic tests after index (42,444 pairs), head computed tomography (CT) was less frequent in the 2018 cohort (HR 0.95; 95% CI 0.92–0.98), whereas electroencephalography (EEG; HR 0.95; 95% CI 0.86–1.05) and brain magnetic resonance imaging (MRI; HR 1.02; 95% CI 0.99–1.06) did not differ. With EEG, head CT and brain MRI in the year before index added to the propensity model and the covariate window restricted to that year (93 characteristics, 56,909 pairs), the epilepsy HR was 0.93 (95% CI 0.83–1.03).

To test whether the association reflected selection of the patients who took up the new vaccine first, the cohorts were restricted in three ways (Supplementary Table 11). In patients with a recorded visit 1–2 years before index, a marker of established care (34,055 pairs), the epilepsy HR was 0.90 (95% CI 0.79–1.03). In patients without cerebrovascular disease or dementia before index (54,376 pairs), epilepsy was recorded in 571 versus 610 patients (1.05% versus 1.12%; HR 0.95; 95% CI 0.85–1.07), against 617 versus 710 (1.13% versus 1.31%) in the full cohorts on the same data. With age 60–75 years at index (51,586 pairs), the epilepsy HR was 0.87 (95% CI 0.77–0.97). Mortality remained lower in the 2018 cohort in all three (HRs 0.88–0.92). For the primary estimate the E value was 1.52 (1.09 at the confidence limit closest to the null); under the E-value assumptions, an unmeasured confounder associated with both era and epilepsy by a risk ratio of about 1.5, beyond the 95 matched characteristics, could explain the estimate. The mortality estimate had a similar E value (1.46).

### Calendar and temporal analyses

To separate a vaccine effect from a calendar effect, the repeated primary comparison was carried out in adults vaccinated with tetanus, diphtheria and pertussis vaccine (Tdap), whose formulation did not change between the two windows (72,102 pairs). In the Tdap cohorts, mortality (HR 1.01; 95% CI 0.98–1.04), the acute-condition negative control (HR 0.98; 95% CI 0.93–1.04), cerebral infarction (HR 0.97; 95% CI 0.92–1.01) and dementia or delirium (HR 1.00; 95% CI 0.95–1.04) did not differ between 2018 and 2017, and epilepsy was numerically lower in 2018 (HR 0.95; 95% CI 0.88–1.03; Fig. 3a,b). Dividing each zoster-cohort HR by the corresponding Tdap HR, an exploratory adjustment that assumes shared secular trends, gave 0.97 (95% CI 0.85–1.11) for epilepsy, 0.91 (95% CI 0.86–0.97) for all-cause mortality, 0.93 (95% CI 0.86–1.00) for cerebral infarction and 0.88 (95% CI 0.81–0.94) for dementia or delirium (Fig. 3c). The same calibration in the 39-characteristic model gave 0.92 (95% CI 0.80–1.05) for epilepsy (Supplementary Table 9).

**Figure 3.**
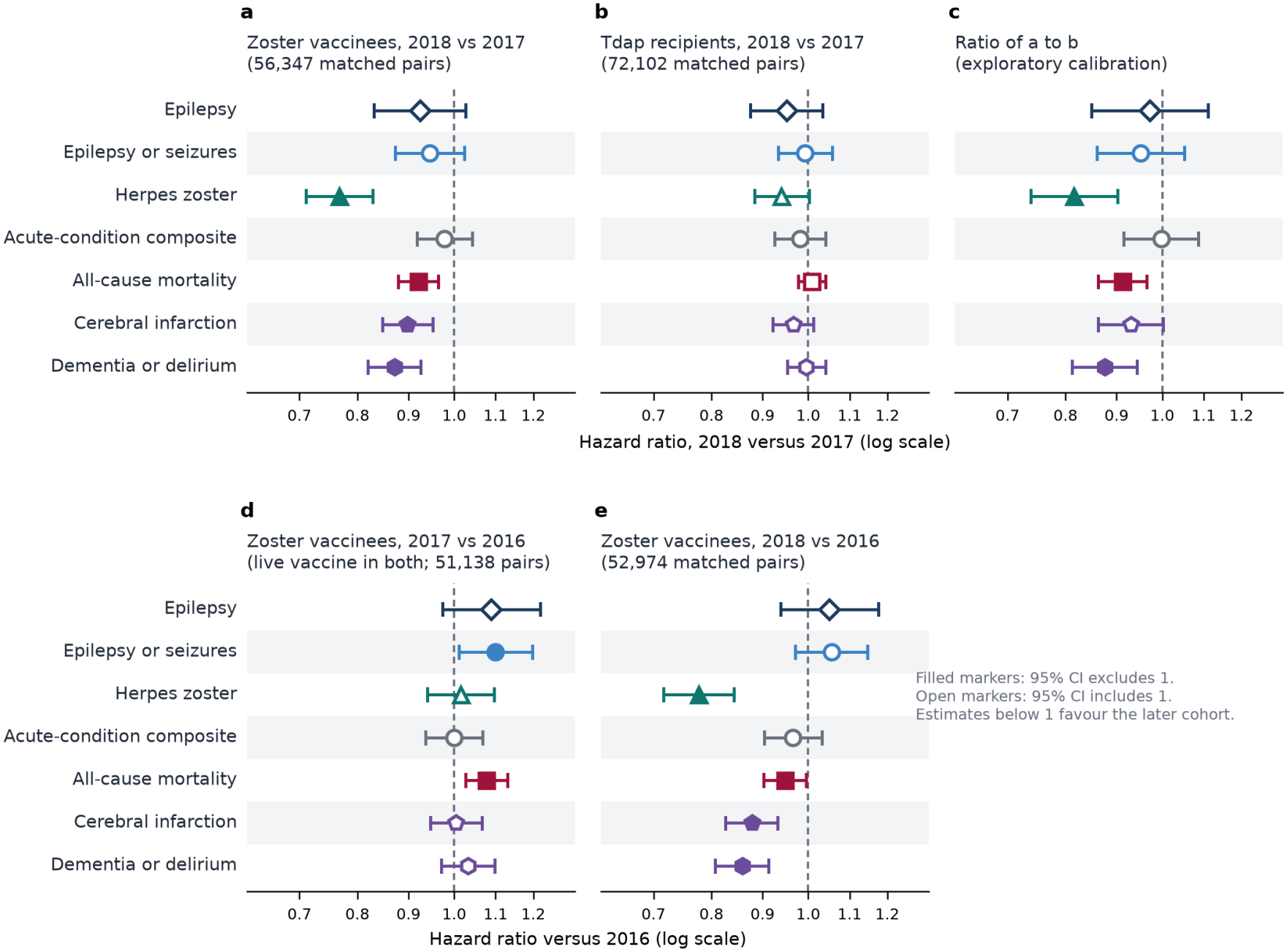
Calendar comparisons

Hazard ratios for seven outcomes in zoster-vaccine cohorts of 2018 versus 2017 (a, 56,347 matched pairs), in Tdap cohorts vaccinated in the same two calendar windows (b, 72,102 matched pairs), and the ratio of the two (c), an exploratory calibration that assumes the two cohort pairs share the same secular trends; and in zoster-vaccine cohorts of 2017 versus 2016, both seasons of the live vaccine (d, 51,138 matched pairs), and of 2018 versus 2016 (e, 52,974 matched pairs). All analyses were secondary analyses with 90 matching characteristics; the primary model is shown in Fig. 2a. Filled markers indicate that the 95% confidence interval excludes 1; open markers that it includes 1. Estimates below 1 favour the later cohort. Skin cancer and the epilepsy-or-death composite are not shown. Values are given in Supplementary Table 11. CI, confidence interval; Tdap, tetanus, diphtheria and pertussis vaccine.

To estimate how much two vaccination seasons differ when the vaccine does not change, zoster vaccinees of 2017 were compared with those of 2016, both seasons of the live vaccine (51,138 pairs). Epilepsy was more frequent in the 2017 cohort (HR 1.09; 95% CI 0.97–1.22), as were epilepsy or seizures (HR 1.10; 95% CI 1.01–1.20) and all-cause mortality (HR 1.08; 95% CI 1.03–1.13), whereas herpes zoster (HR 1.02; 95% CI 0.94– 1.10) and the acute-condition negative control (HR 1.00; 95% CI 0.94–1.07) did not differ (Fig. 3d). Compared directly with the 2016 cohort, the 2018 cohort had an epilepsy HR of 1.05 (95% CI 0.94–1.18; 52,974 pairs), less herpes zoster (HR 0.78; 95% CI 0.72–0.84) and slightly lower mortality, with an upper limit just below 1 (HR 0.95; 95% CI 0.90–1.00; Fig. 3e). In Tdap recipients, epilepsy did not differ between 2017 and 2016 (HR 1.01; 95% CI 0.93–1.10).

To examine whether any association was constant over follow-up, the repeated primary comparison was divided into three windows (56,347 pairs; Supplementary Table 11). The epilepsy HR was 0.90 (95% CI 0.68–1.20) for days 31–365, 0.88 (95% CI 0.73–1.05) for days 366–1,260 and 0.96 (95% CI 0.82–1.11) for days 1,260–2,555. Herpes zoster was lower in all three windows, most in days 366–1,260 (HR 0.69; 95% CI 0.60–0.78), and in days 31–365 (HR 0.81; 95% CI 0.66–0.99) less so than dementia or delirium (HR 0.74; 95% CI 0.61–0.90). Skin cancer was more frequent in the 2018 cohort in days 366–1,260 (HR 1.12; 95% CI 1.03–1.22). Mortality did not differ in days 31–365 (HR 0.96; 95% CI 0.79–1.17) or days 366–1,260 (HR 0.97; 95% CI 0.89–1.05) and was lower in days 1,260– 2,555 (HR 0.90; 95% CI 0.85–0.95). The interval analysis of the 39-characteristic model is given in Supplementary Table 10 and Supplementary Fig. 2.

## Discussion

We studied 48,535 matched pairs of adults aged 60 years or older in a natural experiment created by the replacement of the live by the recombinant zoster vaccine. Our principal finding is that vaccination in the first recombinant season was associated with a 12% lower hazard of a first recorded epilepsy diagnosis over seven years than vaccination with the live vaccine a year earlier. The absolute difference was 0.17 percentage points. The association was consistent in direction when we repeated the comparison three times on later network data and across sensitivity analyses of adjustment, vaccine coding, outcome definition and selection of early vaccinees. It attenuated in some, most after calibration against secular trends in Tdap recipients. Herpes zoster, cerebral infarction, dementia and delirium, and all-cause mortality were also lower in the 2018 cohort. Our findings suggest that the recombinant vaccine may lower the risk of late-onset epilepsy, directly or through its risk factors.

The recombinant vaccine could lower the risk of epilepsy through several pathways. Indirectly, it could act through the two leading causes of late-onset epilepsy. Herpes zoster raises the short-term risk of stroke,[8] vaccination attenuates this excess,[10] and stroke strongly predicts incident epilepsy in older adults;[5,20] because post-stroke epilepsy accrues over years,[21] part of such an effect would fall beyond a seven-year window. Zoster vaccination has also been associated with a lower risk of dementia,[14,16–18] another major cause of late-onset epilepsy.[3,5] Directly, preventing reactivation would spare older adults the cerebral vasculopathy and infarction that varicella zoster virus can cause.[22] The AS01 adjuvant, which has been associated with lower dementia risk in vaccines against both zoster and respiratory syncytial virus,[23] could also modulate neuroinflammation, a process implicated in epileptogenesis.[24] The introduction in 2023 of an adjuvanted and a non-adjuvanted vaccine against respiratory syncytial virus[25,26] offers a way to separate an adjuvant effect from an antiviral one.

Several findings increase our confidence in a protective association. The hazard of epilepsy was lower in the 2018 cohort in the primary analysis and in every sensitivity analysis. These included matching on the 83 covariates of the cardiovascular study in the same network[15] and restriction to patients with a record naming the product, to patients in established care and to ages 60–75 years. The association held when seizures related to external causes were excluded from the outcome and was stronger for status epilepticus, the most specific epilepsy outcome available. Herpes zoster, the positive control, was less frequent in the 2018 cohort. The two negative controls, an acute-condition composite and skin cancer, and six surveillance probes were largely unchanged, which argues against a major difference in healthcare use. Cerebral infarction and dementia, the two outcomes on the indirect pathways, were lower as well.

Other findings are ambiguous or point the other way. Zoster vaccinees of 2017 had more newly recorded epilepsy and higher mortality than those of 2016, although both received the live vaccine, and the 2018 cohort did not differ from the 2016 cohort in epilepsy. There are several potential explanations. First, the 2017 reference cohort may have had a high epilepsy rate by chance or through its composition, in which case part or all of the main contrast would reflect the reference season. Second, a network-wide change in epilepsy coding between these years is less likely, because Tdap recipients showed no such difference. Third, early adopters of a newly licensed vaccine may have been healthier. Dementia or delirium was already lower in the first year after vaccination, by at least as much as herpes zoster, which points to some selection into the first recombinant season. Calibration against secular trends in Tdap recipients also attenuated the association; this exploratory adjustment assumes that the zoster and Tdap cohorts share the same trends. New antiseizure-medication initiation did not differ, but most initiations in this age group are for pain and other indications, so this outcome is a poor proxy for epilepsy.

All-cause mortality was lower in the 2018 cohort, by a similar proportion as epilepsy. Mortality was prespecified as an indicator of residual confounding, but it is an imperfect one, because fewer zoster infections, strokes and dementia diagnoses could account for part or all of the difference, as a vaccine effect would. Mortality also differed between two seasons of the live vaccine, however, so our data cannot separate an epilepsy-specific effect from a residual difference in health status. Restricted to people without cerebrovascular disease or dementia before index, the association was weaker, with fewer events mainly in the 2017 cohort. This pattern is compatible with an effect that depends in part on people with these conditions.

Our findings extend two prominent previous applications of this natural experiment in the same network. The dementia analysis reported more diagnosis-free time in the recombinant era,[14] which a recent meta-analysis rated as low-certainty evidence,[27] and the lower dementia risk observed here agrees with it. The cardiovascular analysis found no difference in ischaemic stroke overall,[15] whereas cerebral infarction was lower here; the two studies used different metrics, and that analysis did not report all-cause mortality in the same form. Cohorts with product-level exposure have reported less myocardial infarction and stroke after the recombinant vaccine,[9,19] and natural experiments of the live vaccine in Wales and Australia have reported less dementia.[16,18] The present finding adds epilepsy to these vascular and neurological associations of zoster vaccination.

Our study has several strengths. First, calendar era separated the two products almost completely, and nearly all patients had a record naming the product. Second, matching balanced demographic, clinical, frailty and preventive-care characteristics. Third, positive and negative control outcomes, a calendar control cohort and comparisons between seasons without a change of vaccine tested alternative explanations directly.

This study has limitations. First, residual confounding by health status cannot be excluded; healthy-vaccinee bias is common in vaccine studies[28,29] and would bias the estimate towards benefit. The largely null negative controls and the absence of a mortality difference in Tdap recipients argue against a major residual bias, and an unmeasured confounder would need moderate strength to explain the estimate. Second, the outcome is a first recorded epilepsy code, which does not establish the clinical definition of epilepsy.[30] In validation studies, epilepsy codes alone had variable positive predictive value, which was highest when combined with antiseizure medication;[31] such combinations and the validated case definitions[32,33] could not be specified on the platform. Misclassification of this kind would mostly bias the estimate towards the null, and the association held when acute symptomatic seizures were excluded. Third, herpes zoster was reduced less than the efficacy in placebo-controlled trials would predict, about 90 to 97% for RZV[11,12] and 51% for ZVL,[34] waning with age and time.[35] Dose completion was unknown and part of the 2017 cohort later received the recombinant vaccine; this dilution would also bias the estimates towards the null.

Fourth, matching retained less than half of the 2018 cohort, so the estimates apply to a population resembling the 2017 cohort. Fifth, competing-risk models and mediation analysis require individual-level data, which the federated platform does not provide. The epilepsy-or-death composite gave a consistent result, and competing death, which was less frequent in the 2018 cohort, cannot explain fewer epilepsy diagnoses. Finally, the study was not preregistered, and the secondary analyses, informed by the primary results, were not adjusted for multiplicity; single secondary estimates, such as the stronger association for status epilepticus, are hypothesis-generating.

In conclusion, results of this natural experiment suggest that the recombinant zoster vaccine was associated with fewer new epilepsy diagnoses over seven years than the live vaccine, together with fewer strokes and dementia diagnoses. The consistent direction across sensitivity analyses supports the hypothesis that the vaccine lowers the risk of late-onset epilepsy, through its risk factors or through direct effects on epileptogenesis. While confirmatory studies are needed to establish causality, these findings identify the recombinant vaccine as a candidate for the prevention of late-onset epilepsy. If confirmed, they would add a neurological benefit to a vaccine already recommended for older adults to prevent herpes zoster and its complications.[13,36] Because the live vaccine was discontinued in the United States in 2020,[36] replication will depend on the United Kingdom and Australia, which switched in 2023,[37,38] ideally with more than one reference season and with individual-level data that can quantify how much of the association passes through stroke and dementia.

## Methods

### Study design and data source

We conducted a retrospective, propensity score-matched cohort study using aggregate analyses generated in the TriNetX US Collaborative Network, a federated platform that provides access to de-identified electronic health record (EHR) data from participating healthcare organizations (HCOs).[39] The 39-characteristic model was executed on August 30, 2026, and the primary model on September 1, 2026; in both, 70 HCOs were queried and responded, 60 contributing patients to the 2018 cohort and 58 to the 2017 cohort. The Tdap and age-restricted analyses of the 39-characteristic model, run on September 1, 2026, drew on 71 HCOs. Secondary analyses, informed by the primary results, were run on October 6 and 7, 2026, with 66 HCOs contributing to the 2018 cohort and 64 to the 2017 cohort, and on November 14 and 15, 2026, with 77 or 78 of 79 HCOs online. The platform re-matches the cohorts against the network data current at each run, so these later runs differ from the primary analysis in data as well as in specification. Data are harmonized by the platform before they enter the network,[39] and no study-specific data cleaning was possible on aggregate output. Reporting was informed by the RECORD extension for studies using routinely collected health data,[40] and the completed checklist is provided as a supplementary file.

We compared patients vaccinated during April 1 to September 30, 2018 (RZV era) with patients vaccinated during April 1 to September 30, 2017 (ZVL era). Restricting both cohorts to the same six calendar months was intended to reduce seasonal differences. The index date was the first qualifying zoster-vaccine record in the applicable window.

### Cohort definitions and exposure proxy

Eligible patients were aged at least 60 years at index. The 2018 cohort required any of Current Procedural Terminology (CPT) 90750, Anatomical Therapeutic Chemical (ATC) J07BK or vaccines administered (CVX) 188; the 2017 cohort required any of CPT 90736, ATC J07BK, CVX 188 or RxNorm 1292422. The procedure codes are product-specific. In the platform’s medication hierarchy, CVX 188 (zoster vaccine, unspecified formulation) is a parent term whose children are the RxNorm ingredients of the two vaccines, varicella zoster virus glycoprotein E (RxNorm 1986821; recombinant vaccine) and the live Oka-Merck strain (RxNorm 1292422), so the definitions captured product-specific medication records as well as records that do not name the product. The product-specific CVX codes 121 and 187 are not offered as separate terms. To quantify how completely calendar era separates the two products, we counted patients aged at least 60 years with a first record of CPT 90750 or CPT 90736 in each calendar year from 2013 to 2025 (Fig. 1a,b). In a secondary analysis, product-confirmed cohorts required a record of the expected product in the index season (CPT 90750 or RxNorm 1986821 in 2018; CPT 90736 or RxNorm 1292422 in 2017), with all other criteria unchanged.

Patients were excluded if they had any record, at any time up to 1 day before index, of zoster vaccination (CPT 90750, CPT 90736, ATC J07BK, CVX 188 or RxNorm 1292422), convulsions (ICD-10-CM R56), epilepsy (G40), disorders of the immune mechanism (D80–D89), HIV disease (B20) or lymphoid and haematopoietic malignancy (C81–C96). A separate one-year exclusion removed patients whose most recent record on or before index included systemic immunosuppressants (ATC L04), intranasal corticosteroids (ATC R01AD), radiation oncology treatment (CPT category 1010843) or chemotherapy (TriNetX curated term 1002). The corticosteroid element did not exclude patients receiving systemic corticosteroids; it removed a group defined by allergic rhinitis and outpatient contact, a marker of healthcare use. Supplementary Table 1 reproduces the implemented definitions. In a later characteristics check of the cohort definitions, a zoster-vaccine record before index was nonetheless present in 486 of 143,784 patients in the 2018 cohort (0.3%), mostly medication records of the recombinant ingredient (472), and in 50 of 59,112 in the 2017 cohort (0.1%). The characteristics window ends 1 day before index, as does the exclusion window, and the reason for the discrepancy could not be identified from aggregate output (Supplementary Table 12).

### Propensity score matching

The primary model matched 1:1 on 95 characteristics in three blocks (Supplementary Table 1). The first block comprised 39 characteristics: nine demographic variables, 24 diagnoses (cardiovascular and cerebrovascular disease, intracranial tumours and injury, degenerative nervous-system disease, dementia, alcohol-related disorders) and six medication or preventive-care variables (antiseizure drugs, antidepressants, other central nervous-system medications, antipsychotics, influenza and pneumococcal vaccination). The second block comprised 17 claims-based frailty markers corresponding to the domains of published frailty instruments;[41–43] these instruments cannot be computed as weighted scores from aggregate output, and their constituent markers entered the propensity model directly. The third block comprised 39 markers of preventive-care contact (general adult medical examination, screening for colon, rectal and breast malignancy, influenza vaccine product and administration codes, and preventive-medicine evaluation and management codes).

Matching used the platform’s standard implementation, unmodified for this study. Propensity scores were estimated by logistic regression (scikit-learn implementation) from the specified characteristics, and patients were matched 1:1 by greedy nearest-neighbour matching without replacement, with a caliper of 0.1 pooled standard deviations and randomized row order.[15,39] Covariates were ascertained from all available record history up to and including 1 day before the index date. Balance was assessed by standardized mean differences, with an absolute SMD below 0.10 treated as acceptable; in the primary model every added marker was balanced to an absolute SMD of 0.029 or below. Complete balance results for all 107 displayed characteristics are given in Supplementary Table 2, and balance tables for the other executed models in Supplementary Data 1.

### Analysis hierarchy

Three sets of matched cohorts are referred to throughout. The 39-characteristic model (first block alone; 47,746 pairs) was executed first, and the interval-specific, secular-trend and age-restricted analyses were run on it at that time, because each additional analysis required a separate platform run. The primary model (95 characteristics; 48,535 pairs) adds the frailty and preventive-care blocks; the intermediate models with each block alone (56 and 78 characteristics) are compared with it in Supplementary Table 4. The secondary analyses were executed in a separate TriNetX study with the cohort definitions re-implemented unchanged and the characteristics of the primary model, and the calendar, interval and age analyses in the main text come from the latest runs. Five procedure terms of the preventive-care block (CPT 90689, CPT 90756, Healthcare Common Procedure Coding System (HCPCS) G0468, G0106 and G0120) were not rendered by the platform in these later data, so matching used the remaining 90 characteristics without substitute terms. Because the platform re-matches the cohorts at each run, matched-pair counts differ between analyses. Several runs returned the warning that one or more HCOs had failed to return results; in the latest runs, such analyses were repeated, and only complete runs were used. Every executed analysis is listed with its date, model, matched pairs and status in Supplementary Table 7; runs suppressed because of small counts or returning no result are reported as such, and none is counted as zero events. No analysis plan was registered before execution; the frailty and preventive-care blocks were added in sequence after the behaviour of the control outcomes had been examined.

### Outcomes

The primary outcome was a first recorded diagnosis of epilepsy (ICD-10-CM G40) from day 1 through day 2,555 after index; patients with an epilepsy diagnosis before the start of the outcome window were excluded from that analysis. The clinical definition of epilepsy requires recurrent unprovoked seizures, one unprovoked seizure with a high recurrence risk, or an epilepsy syndrome,[30] so the endpoint is a newly recorded epilepsy code, which does not establish that clinical definition. The G40 diagnosis code block includes G40.5 (epileptic seizures related to external causes), which corresponds to acute symptomatic seizures, and G40.9 (epilepsy, unspecified), which in US practice is often applied to single unprovoked seizures and provisional coding. A patient meeting the clinical definition may also be coded R56 for months before a G40 code appears. Validated algorithms requiring two codes at least 30 days apart or a first code followed by new antiseizure-medication initiation[32,33] could not be specified, because the platform combines the terms of an outcome only with OR, without a requirement for two records or a time link between terms; new antiseizure-medication initiation was analysed as the closest available proxy for treated epilepsy.

The positive control was herpes zoster (ICD-10-CM B02), for which a lower risk was expected in the 2018 cohort. The negative control was an acute-condition composite of acute pancreatitis (K85), acute appendicitis (K35), cholecystitis (K81) or adhesive capsulitis of shoulder (M75.0), chosen because no vaccine effect is plausible; a second negative control, skin cancer (C43–C44), was executed in the same analyses. Secondary outcomes were epilepsy or seizures (G40 or R56), epilepsy or death, cerebral infarction (I63) and dementia or delirium (F01, F02, F03 or F05), the last two being risk factors for epilepsy that may lie on a path from vaccination to epilepsy. The composite was specified to capture cognitive disorders recorded in hospital as well as in outpatient care. Because it combines a neurodegenerative disease with an acute syndrome and did not include Alzheimer’s disease (G30), dementia (F01–F03 or G30) and delirium (F05) were also analysed separately in the secondary analyses. All-cause mortality served as the bias indicator.

Outcomes added in the secondary analyses were epilepsy with G40.5 excluded (G40.0– G40.4, G40.8 and G40.9); new initiation of an antiseizure medication, defined as a first record of any of 14 RxNorm ingredients (Supplementary Table 1), without gabapentinoids and benzodiazepines, which in this age group are prescribed mainly for pain and anxiety; and status epilepticus, defined from the 28 ICD-10-CM codes within G40 that specify it. EEG (CPT 95812, 95813, 95816, 95819 or 95822), head CT (CPT 70450, 70460 or 70470) and brain MRI (CPT 70551, 70552 or 70553) after index were analysed without exclusion of prior tests; EEG was included in two runs with different matched cohorts, and the main text reports the run that analysed all three tests (both in Supplementary Table 6). Dementia (F01, F02, F03 or G30) and delirium (F05) were analysed as separate outcomes from day 366 through day 2,555, and all-cause mortality was analysed by interval as a standalone outcome, because the platform returned no result when the death term was combined with other outcomes. In the latest runs, each analysis was run twice on the same cohorts, once with nine diagnosis outcomes, including dementia and delirium from day 1, and once with all-cause mortality and epilepsy or death; matched-pair counts of the two runs differed by at most four pairs. Nine negative-control outcomes ascertained through acute or mechanical presentations and six further probes of surveillance or confounding completed the panel (Supplementary Table 3). Because fewer than the prespecified minimum of 20 controls were available, the panels were used for falsification only and not for empirical calibration.[44]

### Statistical analysis

All analyses were performed within TriNetX on the matched cohorts. For each outcome the platform reported the number at risk, the number with the outcome, risk, risk difference, risk ratio and odds ratio with 95% CIs, Kaplan–Meier estimates with daily intervals, an HR with 95% CI, a log-rank test and a proportional-hazards diagnostic; patients were censored after their last record in the EHR. A characteristic or outcome was counted as present only when a code was recorded, absence of a code was treated as absence, and missing values could not be imputed. The primary estimand was the HR for a first recorded epilepsy diagnosis from day 1 through day 2,555 (7 years) in the population retained by 1:1 matching; because matching retained 95.8% of the 2017 input and 39.4% of the 2018 input, that population approximates the 2017 cohort and does not represent the 2018 population or the network as a whole. Hazard ratios, risk ratios, odds ratios and risk differences computed from one dataset are re-expressions of the same comparison and do not confirm one another; HRs are reported in the text and risk ratios in the tables.

To examine whether any association was constant over follow-up, the same outcomes were reanalysed for three consecutive windows, days 31–365, 366–1,260 and 1,260– 2,555, in the identically matched 39-characteristic cohorts and, in the secondary analyses, in the 90-characteristic cohorts; the platform’s window boundaries are inclusive, so day 1,260 belongs to both the second and the third interval. The interval analyses are reported without adjustment for multiplicity, and the epilepsy-or-death composite, whose events are mostly deaths, is not reported by interval; no formal test of a time-varying effect was prespecified, and the platform’s proportional-hazards diagnostic is the only such test available for the full window. Post hoc, E values, the minimum strength of association on the risk-ratio scale that an unmeasured confounder would need with both vaccination era and outcome to move an estimate to the null,[45] were computed from the hazard ratios of the primary model with the risk-ratio formula, because the HR approximates the risk ratio for a rare outcome.

### Control and sensitivity analyses

To test whether the estimates reflect vaccine formulation or the calendar windows themselves, the 39-characteristic analysis was repeated with an index vaccination that underwent no formulation change between the windows: adults aged at least 60 years with a first Tdap vaccination (CVX 115 or CPT 90715) in April to September 2018 and 2017, with the same matching characteristics, outcomes, window and exclusions, extended to exclude prior zoster vaccination and prior Tdap. Calibrated estimates were computed as the ratio of the zoster-cohort HR to the Tdap-cohort HR, with the standard error of the log ratio taken as the root sum of squares of the component standard errors. This exploratory adjustment assumes that the two cohort pairs share the same secular trends; its interval is approximately valid because the two analyses draw on essentially disjoint patients after the zoster-vaccination exclusion. Because control patients could be vaccinated against zoster during follow-up, a sensitivity analysis repeated the control with zoster vaccination excluded at any time; this conditions on the absence of a post-index event and is reported alongside the primary control (Supplementary Results). In the secondary analyses, the Tdap comparison of 2018 versus 2017 was repeated with the characteristics of the primary model, and two comparisons between seasons without a change of vaccine were added, Tdap recipients and zoster vaccinees in April to September 2017 versus 2016, with the same exclusions and outcome window. The Tdap comparison and the zoster comparison of 2017 versus 2016 were run twice, the latest on 90 characteristics, and zoster vaccinees of 2018 were also compared directly with those of 2016.

The propensity model was extended from 39 to 56 characteristics by adding the frailty markers, to 78 by adding the preventive-care markers instead, and to 95 by adding both, to test whether unmeasured frailty or engagement with elective care accounted for the uniform reductions. Because matching in the 39-characteristic model retained only 40.4% of the 2018 cohort (47,746 of 118,153 patients entering that model) and preferentially discarded its oldest stratum, the analysis was repeated with the age filter set to 60 to 75 years in both cohorts. In the platform this filter applies to the most recent recorded age; combined with the requirement of at least 60 years at the index event, it restricts age at index to approximately 60 to 68 years and conditions on the presence of a recent record, so it is a sensitivity analysis on age composition and does not provide an unbiased age-stratified estimate. In the secondary analyses the restriction was attached to each qualifying vaccination event instead, so that age at index was 60 to 75 years. Further cohort variants were derived from the same definitions: a one-year diagnostic-intensity model, which restricted the covariate window to 365 to 1 day before index and added aggregate terms for EEG, head CT and brain MRI to the 90 characteristics; and cohorts with and without the product-specific procedure code (CPT 90750 in 2018, CPT 90736 in 2017) in the index season, which stratify by how vaccination was recorded (Supplementary Results); the standalone cerebral-infarction analysis (I63, prior I63 excluded) was also run in the cohorts without the procedure code. A further count identified patients meeting the 2017 definition with CPT 90750 recorded on or after October 1, 2017. Two further restrictions addressed selection: a recorded visit of any type 365 to 730 days before index (established care) and no record before index of cerebrovascular disease (I60–I63 or I69) or dementia (F01–F03 or G30). A separate model matched the base cohorts on the 83 covariates of the cardiovascular analysis in the same network;[15] 82 appeared in the balance table because the platform assigns the same code to male sex and married status. Native exports of all secondary analyses (22 completed analyses from the first series and 26 complete runs of 24 analyses from the second; the repeated primary comparison was run on both days) are available from the corresponding author on request.

### Ethics and data governance

This study used exclusively de-identified, aggregated data from the TriNetX federated network. TriNetX operates in compliance with the Health Insurance Portability and Accountability Act (HIPAA), holds ISO 27001:2013 certification, and operates under a waiver of informed consent. De-identification is performed in accordance with the HIPAA Privacy Rule (§164.514(b)(1) and §164.514(a)). Analyses of such de-identified data are considered non-human-subjects research and are therefore exempt from institutional review board approval.

## Supporting information

RECORD checklist

## Code availability

No custom analysis code was used. All analyses were executed within the TriNetX platform using its built-in propensity score matching and survival routines; calibrated ratios and E values were calculated from the platform’s estimates with the formulae given in Methods, and figures were generated from the aggregate estimates reported here.

## Data Availability

The study used aggregate analyses generated in the TriNetX US Collaborative Network. Patient-level data were not included in the exported report. Access to underlying network data is governed by TriNetX and participating HCO agreements. The final reports, native platform exports and query specifications can be provided on request, subject to relevant platform terms and conditions. Source data are provided with this paper. The protocol drafts are available from the corresponding author.

## Acknowledgements

We thank all patients who contribute their data to the TriNetX network. This study received no specific funding.

## Author contributions

CRediT taxonomy. Conceptualization: A.S., M.G. Methodology: A.S., K.-M.S., C.F.-A., M.G., P.C., K.S. Validation: K.-M.S., C.F.-A. Formal analysis: A.S., K.-M.S. Investigation: A.S. Data curation: A.S. Writing - original draft: A.S. Writing - review and editing: all authors. Visualization: A.S. Supervision: R.J.L., P.C., M.G. Project administration: M.G.

All authors meet the four ICMJE authorship criteria: substantial contribution to conception, design, or analysis and interpretation of data; drafting or critical revision of the work; final approval of the version to be published; and agreement to be accountable for all aspects of the work.

