## Supplementary Information for "Recombinant zoster vaccine and the risk of epilepsy in older adults"

### Supplementary Methods

Unless stated otherwise, analyses reported here were executed on the 39-characteristic matched set, the first executed model (Methods of the main text, Analysis hierarchy). Each additional platform run required a separate execution, so the interval-specific analyses were not repeated on the primary 95-characteristic matched set at that time. Balance tables for all seven executed models of August and September 2026 are given in Supplementary Data 1, and the data underlying each figure in the Source Data file. Further analyses were run in a separate TriNetX study (RZV Epilepsy Manuscript Update 2026-10-06, study 404683) on the network data current at each run, on October 6 and 7, 2026 (Supplementary Tables 3 and 6) and on November 14 and 15, 2026 (Supplementary Tables 11 and 12), as described in the Methods of the main text. Their definitions are given in Supplementary Table 1. Adjacent follow-up intervals share the day-1,260 boundary because the platform's window limits are inclusive.

### Supplementary Results

#### Characteristics of the matched population in the primary model

One characteristic remained imbalanced after matching: a zoster-vaccine record before index (CVX 188, which includes its RxNorm children), displayed by the platform but not included in matching. It was recorded in 0.7% of the matched 2018 cohort and 0.1% of the matched 2017 cohort (SMD 0.105). Prior zoster vaccination was an exclusion criterion, and in both primary runs the characteristics window ends 1 day before index, as does the exclusion window (platform settings checked in November 2026), so these are records that the exclusion did not remove. In a characteristics check of the base cohorts in November 2026, such a record was present in 486 of 143,784 patients in the 2018 cohort (0.3%), most of them medication records of the recombinant ingredient (RxNorm 1986821; 472 patients), and in 50 of 59,112 in the 2017 cohort (0.1%; Supplementary Table 12). The reason could not be identified from aggregate output. Retention was selective with respect to this characteristic: 85.7% of 2018 patients carrying it were retained, against 39.4% overall.

Product identification was examined in November 2026. A record naming the expected product in the index season, the procedure code or a medication record of the vaccine's RxNorm ingredient, was present for 132,499 of 139,357 patients in the 2018 cohort (95.1%) and 54,775 of 57,177 in the 2017 cohort (95.8%). In October 2026, 141,100 of 148,344 patients in the 2018 cohort (95.1%) and 51,139 of 59,394 in the 2017 cohort (86.1%) had no product-specific procedure code in the index season; most of these patients had a medication record naming the product, so those counts describe how vaccination was recorded and do not measure uncertainty about the product.

Matching changed the age structure of the 2018 cohort as well as its size. The 74,676 unmatched 2018 patients had an implied mean age of 71.4 years, derived from the cohort and matched means, so matching to the younger 2017 cohort preferentially removed the oldest patients. With a mean age of 65.5 years at index and approximately 72 years at the end of follow-up, the matched population is in early old age; epilepsy incidence rises steeply with age beyond 65 years.

Median follow-up was 2,555 days in both cohorts, with interquartile ranges of 89 and 0 days. The zero interquartile range in the 2017 cohort reflects follow-up concentrated at the 2,555-day analysis limit. A median at this limit implies that more than half of each cohort had a record at or beyond 7 years, which itself selects for continuous contact with a participating healthcare organization.

Before matching, the 2018 cohort had more recorded frailty, with abnormalities of gait and mobility in 4.7% versus 3.0% (SMD 0.092). It also had more preventive-care contact, with general adult medical examination in 35.2% versus 28.7% (SMD 0.139) and influenza vaccine administration in 12.9% versus 7.7% (SMD 0.172). If the recorded frailty reflected poorer health, the frailty imbalance could have concealed a protective association, and the preventive-care imbalance could have created one; more recorded frailty may also reflect fuller ascertainment. After matching, both blocks were balanced (Supplementary Table 2); the intermediate models with each block alone are described below.

#### Newly recorded epilepsy in the 39-characteristic model

After exclusion of patients with an epilepsy diagnosis before the outcome window, 47,733 patients in the 2018 cohort and 47,737 in the 2017 cohort remained at risk. A first epilepsy diagnosis was recorded in 529 and 613 patients, respectively (risk, 1.1% versus 1.3%). The risk difference was −0.18 percentage points (95% CI, −0.31 to −0.04; $P=0.012$), the RR was 0.863 (95% CI, 0.769–0.969), and the OR was 0.862 (95% CI, 0.766–0.968). Crude incidence, computed from mean follow-up, was 1.76 per 1,000 person-years in 2018 and 2.02 per 1,000 person-years in 2017. The rate ratio of 0.873 matches the HR, so the 26.5-day difference in mean follow-up does not drive the result. Both rates exceed published incidence of epilepsy at these ages,[1] consistent with imperfect positive predictive value of a single epilepsy code.

Estimated epilepsy-free survival at the end of follow-up was 98.76% in the 2018 cohort and 98.58% in the 2017 cohort. The HR was 0.874 (95% CI, 0.778–0.982; log-rank $P=0.023$), and the proportional-hazards test did not indicate nonproportionality ($P=0.841$). These estimates are given in Supplementary Table 4.

Days 1–30 were not covered by an interval analysis. For that period, subtracting the interval event counts from the 7-year totals implies 5 first epilepsy codes in each cohort, and subtracting the at-risk denominators implies 6 and 5. The two derivations differ by one patient because adjacent intervals share the day-1,260 boundary. On either derivation the cohorts differed by at most one event in the first month, so no early post-vaccination seizure signal was apparent.

#### Frailty-augmented matching (56 characteristics)

Adding 17 claims-based frailty markers to the 39-characteristic matching model (56 characteristics in total) retained 49,970 patients per cohort. Before matching, the 2018 cohort had a higher recorded prevalence of every frailty marker that differed materially between cohorts. This included abnormalities of gait and mobility (4.7% versus 3.0%; SMD, 0.092), aphagia and dysphagia (4.5% versus 3.3%; 0.062), and specified urinary incontinence (3.5% versus 2.4%; 0.066). This imbalance could have concealed a protective association if it reflected poorer health, although it may also reflect fuller ascertainment. After matching, every frailty marker was balanced to an SMD of 0.010 or below.

Correcting this imbalance changed the estimates little. The HR for epilepsy was 0.888 (95% CI, 0.792–0.996; 549 versus 627 events), against 0.874 in the 39-characteristic matched analysis. The HRs were 0.898 (95% CI, 0.853–0.945) for all-cause mortality, 0.884 (95% CI, 0.831–0.940) for cerebral infarction, and 0.870 (95% CI, 0.815–0.928) for dementia or delirium. The negative control remained null (HR, 1.038; 95% CI, 0.971–1.109), and the HR for the positive control was 0.787 (95% CI, 0.725–0.853). Proportional-hazards tests did not detect departures for any outcome. Estimates are given in Supplementary Tables 4 and 5.

#### Preventive-care engagement matching (78 characteristics)

Before matching, preventive-care contact was more frequent in the 2018 cohort. General adult medical examination was recorded in 35.2% versus 28.7% (SMD, 0.139), influenza vaccine administration in 12.9% versus 7.7% (0.172), colon-cancer screening in 20.8% versus 16.6% (0.106), and screening mammography in 20.1% versus 16.3% (0.098). This is the imbalance expected when a newly licensed vaccine is taken up first by people who use preventive care, and no frailty marker captures it. Adding markers of preventive-care contact to the 39-characteristic model (78 characteristics in total) retained 48,561 patients per cohort and balanced all of these to SMDs of 0.027 or below.

Adjustment improved the behaviour of both control outcomes. The HR for the positive control strengthened from 0.811 in the 39-characteristic analysis to 0.752 (95% CI, 0.692–0.818), and the negative control came closer to unity than in any other zoster-cohort model (HR, 0.989; 95% CI, 0.924–1.058). Mortality, cerebral infarction and dementia or delirium moved only slightly and remained below 1 (HRs, 0.915; 95% CI, 0.869–0.963; 0.897; 95% CI, 0.843–0.955; and 0.888; 95% CI, 0.833–0.948). The HR for epilepsy was 0.896 (95% CI, 0.799–1.006; 543 versus 617 events); the point estimate was close to that of the 39-characteristic analysis, and the confidence interval included 1. For epilepsy or seizures, the HR was 0.946 (95% CI, 0.869–1.030). Estimates are given in Supplementary Table 4.

#### Secular-trend control without zoster vaccination at any time

In a sensitivity analysis of the Tdap cohorts that excluded zoster vaccination at any time, including during follow-up, 86,517 and 86,499 patients were identified and 77,889 were matched per cohort. The HR for herpes zoster became null (0.987; 95% CI, 0.924–1.055), so the modest reduction in the primary Tdap analysis reflected zoster vaccination during follow-up. The HRs were 1.010 (95% CI, 0.981–1.041) for all-cause mortality, 0.972 (95% CI, 0.927–1.020) for cerebral infarction and 0.964 (95% CI, 0.923–1.007) for dementia or delirium. For the negative control the HR was 1.009 (95% CI, 0.952–1.070), and for epilepsy 0.947 (95% CI, 0.875–1.024). Calibrated estimates from this control were materially unchanged (Supplementary Table 9).

#### Interval-specific analyses

In the 39-characteristic matched cohorts, the epilepsy HR was 0.780 (95% CI, 0.556–1.093; 60 versus 77 events) for days 31–365, 0.803 (95% CI, 0.657–0.981; 171 versus 214 events) for days 366–1,260, and 0.943 (95% CI, 0.805–1.106; 293 versus 317 events) for days 1,260–2,555. Corresponding estimates for epilepsy or seizures were 0.865 (95% CI, 0.674–1.110), 0.895 (95% CI, 0.770–1.041), and 0.934 (95% CI, 0.832–1.048); none excluded 1 (Supplementary Table 10 and Supplementary Fig. 2). Point estimates moved towards the null across intervals, but this apparent attenuation is not statistically supported. The CIs overlap almost entirely, the final-interval estimate is compatible with the overall estimate of 0.874, and the overall proportional-hazards diagnostic for epilepsy was not significant ($P=0.841$). These data cannot distinguish an effect of constant magnitude across the 7 years from one that attenuates, and neither pattern should be asserted.

By subtraction, the cohorts differed by at most one event in days 1–30; the excess in the 2017 cohort was then 17 events in days 31–365, 43 in days 366–1,260, and 24 in days 1,260–2,555. The excess was therefore spread over the whole follow-up. Interval estimates for the eight outcomes reported by interval are given in Supplementary Table 10 and Supplementary Fig. 2; they are not adjusted for multiplicity.

#### Cohorts stratified by procedure-code recording (October 2026)

In October 2026, the cohorts were divided by whether the product-specific procedure code was recorded in the index season (Supplementary Table 6 and Supplementary Fig. 1). Without the procedure code (41,303 pairs), the epilepsy HR was 0.956 (95% CI, 0.846–1.081), and cerebral infarction was lower in the 2018 cohort (HR, 0.866; 95% CI, 0.811–0.924; 43,749 pairs). With it (5,040 pairs; 38 versus 51 events), the epilepsy HR was 0.755 (95% CI, 0.496–1.150). The procedure code was recorded for 4.9% of the 2018 cohort and 13.9% of the 2017 cohort and was not matched on. Because most patients in both strata had a record naming the product, the strata separate procedure records from medication records of vaccination, and they were not pooled into a coding-adjusted estimate. The analysis restricted to patients with a record of the expected product is reported in the main text and in Supplementary Table 11.

#### Analyses on November 2026 network data

Each November 2026 analysis was run twice on the same cohorts, once with nine diagnosis outcomes and once with all-cause mortality and epilepsy or death; matched pairs were identical in the two runs except in the 83-covariate model (57,552 and 57,548). Runs that returned the warning that one or more HCOs had failed to return results were repeated without changes, and only complete runs are reported (Supplementary Table 7). The analyses of November 14 used the data refresh of 11:54 am that day with 78 HCOs online; those of November 15 used the refresh of 11:44 pm on November 14, with 78 HCOs online for the 2017-versus-2016, 83-covariate and no-prior-disease analyses and 77 for the same-day reference and the product-confirmed cohorts. Between the two repeated primary comparisons, which differ by one HCO, the epilepsy HR moved from 0.924 (95% CI, 0.831–1.027) to 0.884 (95% CI, 0.793–0.984). In the 83-covariate model, 82 covariates appeared in the balance table, because the platform gives male sex and married status the same code and displayed only married status; female sex was balanced (52.0% versus 52.2%). Results are given in Supplementary Table 11.

### Supplementary Tables

Supplementary Table 1. Executed cohort, matching, and outcome definitions

| Element | Executed definition |
| --- | --- |
| Data source | TriNetX US Collaborative Network; reports generated 30 August to 1 September 2026 (study 394890) and October 6–7 and November 14–15, 2026 (study 404683); each executed run is listed below with its HCO counts |
| Age | At least 60 years at the qualifying index event |
| 2018 index | CPT 90750 OR ATC J07BK OR CVX 188; April 1-September 30, 2018 |
| 2017 index | CPT 90736 OR ATC J07BK OR CVX 188 OR RxNorm 1292422; April 1-September 30, 2017 |
| Exposure interpretation | Calendar era as a proxy for RZV versus ZVL. In the platform's medication hierarchy, CVX 188 is a parent term whose children are RxNorm 1986821 (varicella zoster virus glycoprotein E; recombinant) and RxNorm 1292422 (live Oka-Merck strain); CVX 121 and CVX 187 are not offered as separate terms. In November 2026, 95.1% (2018) and 95.8% (2017) of the base cohorts had a record of the expected product (CPT or RxNorm ingredient) in the index season |
| All-history exclusion, at least 1 day before index | Zoster vaccination (CPT 90750 OR CPT 90736 OR ATC J07BK OR CVX 188 OR RxNorm 1292422) OR convulsions (R56) OR epilepsy (G40) OR disorders of the immune mechanism (D80-D89) OR HIV disease (B20) OR lymphoid and haematopoietic malignancy (C81-C96) |
| One-year exclusion on or before index | Systemic immunosuppressants (ATC L04) OR intranasal corticosteroids (ATC R01AD) OR radiation oncology treatment (CPT category 1010843) OR chemotherapy (TriNetX curated term 1002) |
| Propensity score matching | Primary model: 1:1 matching on 95 characteristics (the 39 original characteristics, 17 frailty markers and 39 preventive-care markers). Original model: 39 characteristics (9 demographic, 24 diagnosis, 6 medication or preventive-care). Logistic-regression propensity score, greedy nearest-neighbour matching without replacement, caliper 0.1 pooled SD, randomized row order |
| 39 original characteristics (first block) | Demographic (9): Age at Index (AI); White (2106–3); |

| | |
| --- | --- |
| | Unknown Race (UNK); Female (F); Not Hispanic or Latino (2186–5); Hispanic or Latino (2135–2); Black or African American (2054–5); Male (M); Asian (2028–9). Diagnoses (24, ICD-10-CM): I10 Essential (primary) hypertension; I11 Hypertensive heart disease; I13 Hypertensive heart and chronic kidney disease; E11 Type 2 diabetes mellitus; I25 Chronic ischaemic heart disease; I48 Atrial fibrillation and flutter; I50 Heart failure; I63 Cerebral infarction; I60 Nontraumatic subarachnoid haemorrhage; I62 Other and unspecified nontraumatic intracranial haemorrhage; G45 Transient cerebral ischaemic attacks and related syndromes; I65 Occlusion and stenosis of precerebral arteries, not resulting in cerebral infarction; S02 Fracture of skull and facial bones; C79.3 Secondary malignant neoplasm of brain and cerebral meninges; C70 Malignant neoplasm of meninges; C71 Malignant neoplasm of brain; D32 Benign neoplasm of meninges; D33 Benign neoplasm of brain and other parts of central nervous system; G32 Other degenerative disorders of nervous system in diseases classified elsewhere; G31 Other degenerative diseases of nervous system, not elsewhere classified; F03 Unspecified dementia; F06 Other mental disorders due to known physiological condition; F10 Alcohol related disorders; S06 Intracranial injury. Medication or preventive care (6, platform concepts): Anticonvulsants (CN400); Antidepressants (CN600); Cns Medications,Other (CN900); Antipsychotics (CN700); Flu (88); PneumoPCV (152) |
| 17 claims-based frailty markers (second block) | ICD-10-CM: R54 Age-related physical debility; R26 Abnormalities of gait and mobility; R29.6 Repeated falls; Z91.81 History of falling; Z99.3 Dependence on wheelchair; R13 Aphagia and dysphagia; E43 Unspecified severe protein-calorie malnutrition; E44 Protein-calorie malnutrition of moderate and mild degree; R64 Cachexia; M62.84 Sarcopenia; L89 Pressure ulcer; N39.4 Other specified urinary incontinence; R32 Unspecified urinary incontinence; Z74 Problems related to care provider dependency; Z75.1 Person awaiting admission to adequate facility elsewhere; Z99.11 Dependence on respirator [ventilator] status; Z51.5 Encounter for palliative care |
| 39 preventive-care markers (third block) | ICD-10-CM encounter codes: Z00.00; Z00.01; Z12.11; Z12.12; Z12.31. Influenza vaccine product and administration codes (CPT/HCPCS): 90630; 90653; 90656; 90658; 90661; 90662; 90673; 90674; 90682; 90686; 90688; 90689; 90756; G0008. Preventive-medicine evaluation and management and wellness visits: 99386; 99387; 99396; 99397; G0402; G0438; G0439; G0468. Colorectal cancer screening: 81528; 82270; 00812; G0104; G0106; G0105; G0120; G0121; G0328. Screening mammography: 77067; 77063; G0202. Characteristics as displayed in Supplementary Table 2 |
| Displayed by the platform but not matched (12) | UN Unknown Ethnicity; 2131–1 Other Race; I12 Hypertensive chronic kidney disease; I15 Secondary hypertension; E13 Other specified diabetes mellitus; E10 Type 1 diabetes mellitus; E78 Disorders of lipoprotein metabolism and other lipidemias; I20 Angina pectoris; I21 Acute myocardial infarction; I67 Other cerebrovascular diseases; K74 Fibrosis and cirrhosis of liver; 188 ZOSTER |
| Primary outcome | First recorded epilepsy diagnosis (G40) from day 1 through day 2,555; patients with the outcome before the window excluded |
| Positive control | Herpes zoster (B02) |
| Negative control | Acute-condition composite: K85 OR K35 OR K81 OR M75.0 |
| Secondary outcomes | Epilepsy or seizures (G40 OR R56); epilepsy or death (G40 OR death); cerebral infarction (I63); dementia or |

| | |
|---|---|
| | delirium (F01 OR F02 OR F03 OR F05). Cerebral infarction and dementia predispose to epilepsy and may lie on a path from vaccination. Dementia (F01 OR F02 OR F03 OR G30) and delirium (F05) were analysed separately in October and November 2026. |
| Bias indicator | All-cause mortality (deceased) |
| Second negative control | Skin cancer (C43-C44); executed in the same cohorts and reported separately |
| Interval analyses | 39-characteristic matched cohorts and, in November 2026, the 90-characteristic cohorts of the repeated primary comparison; outcome windows days 31–365, days 366–1,260, and days 1,260–2,555 |
| Executed platform runs | One row per Compare Outcomes report, as stated in each report header |
| Primary, 95 characteristics | Seizure/Epilepsy Incidence_US_1.11_FRAILTY_HEALTH; generated 1 September 2026; 70 HCOs queried, 60 and 58 contributing patients to the 2018 and 2017 cohorts; 123,211 and 50,659 patients entered the propensity model; 48,535 matched per cohort |
| Original, 39 characteristics | Seizure/Epilepsy Incidence_US_1.11, with three interval reports (days 31–365, 366–1,260 and 1,260–2,555); generated 30 August 2026; 70 HCOs queried, 60 and 58 contributing patients to the 2018 and 2017 cohorts; 118,153 and 48,319 patients entered the propensity model; 47,746 matched per cohort |
| Frailty-augmented, 56 characteristics | Seizure/Epilepsy Incidence_US_1.1_FRAILTY; generated 1 September 2026; 70 HCOs queried, 60 and 58 contributing patients to the 2018 and 2017 cohorts; 123,166 and 50,644 patients entered the propensity model; 49,970 matched per cohort |
| Preventive-care, 78 characteristics | Seizure/Epilepsy Incidence_US_1.11_HEALTH; generated 1 September 2026; 70 HCOs queried, 60 and 58 contributing patients to the 2018 and 2017 cohorts; 123,211 and 50,659 patients entered the propensity model; 48,561 matched per cohort |
| Tdap control, 39 characteristics | Seizure/Epilepsy Incidence_US_1.11 Tdap (index CVX 115 OR CPT 90715 in the same two windows); generated 1 September 2026; 71 HCOs queried, 64 and 66 contributing patients to the 2018 and 2017 cohorts; 126,954 and 126,894 patients entered the propensity model; 119,754 matched per cohort |
| Tdap control without zoster vaccination at any time, 39 characteristics | Seizure/Epilepsy Incidence_US_1.11 Tdap _NoRZV; generated 1 September |

| | |
|---|---|
| | 2026; 71 HCOs queried, 64 and 66 contributing patients to the 2018 and 2017 cohorts; 82,981 and 82,249 patients entered the propensity model; 77,889 matched per cohort |
| Age 60–75 years, 39 characteristics | Seizure/Epilepsy Incidence_US_1.11_60-75 (age filter applied to most recent recorded age); generated 1 September 2026; 71 HCOs queried, 62 and 59 contributing patients to the 2018 and 2017 cohorts; 54,113 and 33,630 patients entered the propensity model; 32,479 matched per cohort |
| Extension analyses, 90 of 95 characteristics | TriNetX study RZV Epilepsy Manuscript Update 2026-10-06 (404683), US Collaborative Network; run October 6 and 7, 2026, on the network data current at that time (last data refresh October 7, 2026; 78 HCOs on the network, 77 online). Base cohort definitions re-implemented unchanged: 148,344 patients from 66 HCOs (2018) and 59,394 from 64 HCOs (2017). Five frozen preventive-care terms were not rendered and could not be selected (CPT 90689, CPT 90756, HCPCS G0468, HCPCS G0106, HCPCS G0120); no substitute terms were used. Matching re-run by the platform at each outcome run; most runs returned the warning that one or more HCOs failed to return results. Native exports: available from the corresponding author on request |
| Extension outcome definitions | Epilepsy excluding G40.5: G40.0, G40.1, G40.2, G40.3, G40.4, G40.8, G40.9. New antiseizure-medication initiation: any of 14 RxNorm ingredients, joined by OR, with no exclusion term; gabapentinoids and benzodiazepines are not on the list. RxNorm codes in parentheses: levetiracetam (114477); eslicarbazepine (1482502); perampanel (1356552); lamotrigine (28439); lacosamide (623400); valproate (40254); carbamazepine (2002); oxcarbazepine (32624); phenytoin (8183); phenobarbital (8134); topiramate (38404); zonisamide (39998); brivaracetam (1739745); cenobamate (2265690). Status epilepticus: the 28 ICD-10-CM codes within G40 that specify status epilepticus. |

| | |
|---|---|
| | EEG: CPT 95812, 95813, 95816, 95819, 95822; head CT: CPT 70450, 70460, 70470; brain MRI: CPT 70551, 70552, 70553 (tests analysed without prior-test exclusion). Dementia: F01 OR F02 OR F03 OR G30; delirium: F05 (both days 366–2,555). All-cause mortality (deceased) as a standalone outcome by interval. Cerebral infarction: I63, prior I63 excluded |
| Negative-control panels | Capture-robust (acute or mechanical presentations): K35; K81; K40; K57; H60; M72.2; N20 OR N21 OR N22 OR N23; H33; K56.2 OR K56.6 OR K56.7. Surveillance and confounding probes: L60.0; H00; M72.0; L57.0; C43 OR C44; K85. Chosen before results; fewer than the prespecified minimum of 20 controls, so used for falsification only |
| Extension cohort variants | One-year diagnostic-intensity model: covariate window 365 to 1 day before index; 90 characteristics plus EEG, head CT and brain MRI procedure hierarchies (93). Event-age cohorts: age 60–75 years attached to each qualifying vaccination term (119,767 and 54,970 patients). Procedure-coded cohorts: CPT 90750 (2018) or CPT 90736 (2017) required in the index season. Cohorts without the procedure code: the product-specific CPT code excluded in the index season (141,100 and 51,139 patients). Tdap 2018 versus 2017 on the 95-characteristic model; Tdap 2017 versus 2016 (Tdap 2016 cohort 67,885 patients); zoster vaccinees 2017 versus 2016, both live attenuated vaccine (2016 cohort 56,849 patients). 2017 comparator with CPT 90750 on or after October 1, 2017: 3,789 patients |
| Not estimable in the extension analyses | Days 1–30 (epilepsy; all-cause mortality): results suppressed by the platform because of small counts. Days 1,260–2,555 (epilepsy): no result returned. Two multi-outcome runs that included the deceased term: no result returned. Two-outcome stroke run: timed out. Established-care restriction: not executed in October (executed in November 2026). None of these is a zero-event result |

| | |
| --- | --- |
| November 2026 analyses, 90 characteristics | TriNetX study 404683, US Collaborative Network; run November 14 and 15, 2026 (last data refresh November 14, 2026, 11:54 am for the runs of November 14 and 11:44 pm for those of November 15; 77 or 78 of 79 HCOs online). The same 90 characteristics as in October. Each analysis run twice on the same cohorts: nine diagnosis outcomes (epilepsy; epilepsy or seizures; herpes zoster; acute-condition composite; skin cancer; cerebral infarction; dementia or delirium; dementia, F01 OR F02 OR F03 OR G30; delirium, F05; patients with the outcome before the window excluded) and two death outcomes (all-cause mortality, prior events not excluded; epilepsy or death, G40 OR deceased, prior events excluded). Native exports: available from the corresponding author on request |
| November 2026 cohort variants | Product-confirmed cohorts: CPT 90750 OR RxNorm 1986821 (2018) and CPT 90736 OR RxNorm 1292422 (2017) required in the index season, all other criteria unchanged (132,499 and 54,775 patients). Established care: a visit of any type 365 to 730 days before the first qualifying vaccination (105,438 and 35,938 patients). No prior cerebrovascular disease or dementia: I60, I61, I62, I63, I69, F01, F02, F03 or G30 added to the all-history exclusion (138,704 and 57,148 patients). Age 60–75 years attached to each qualifying vaccination term (116,644 and 54,667 patients). Tdap 2018 versus 2017 (84,061 and 75,948 patients); zoster vaccinees 2018 versus 2016 and 2017 versus 2016 (2016 cohort 56,948 patients). 83-covariate model: the covariates of the cardiovascular analysis in the same network (main-text ref. 15); 82 were displayed because male sex and married status share one code |
| Not executable on the platform | Product-specific CVX codes 121 and 187: not offered as terms. Validated epilepsy case definitions (two codes on separate dates; a code followed by new antiseizure treatment): the terms of an outcome combine only with OR, without a time link between terms |

**Abbreviations:** ATC, Anatomical Therapeutic Chemical classification; CPT, Current Procedural Terminology; CVX, vaccine administered code set; HCO, healthcare organization; ICD-10-CM, International Classification of Diseases, Tenth Revision, Clinical Modification; RZV, recombinant zoster vaccine; SD, standard deviation; ZVL, zoster vaccine live.

Supplementary Table 2. Complete balance table for the primary 95-characteristic propensity model

| Code | Characteristic | 2018, before | 2017, before | SMD before | 2018, after | 2017, after | SMD after |
|---|---|---|---|---|---|---|---|
| AI | Age at Index | 100% | 100% | 0.643 | 100% | 100% | 0.003 |
| 2106–3 | White | 82.4% | 76.7% | 0.143 | 77.9% | 78.1% | 0.005 |
| UNK | Unknown Race | 3.7% | 3.4% | 0.017 | 3.5% | 3.5% | <0.001 |
| F | Female | 57.0% | 55.6% | 0.027 | 54.3% | 55.2% | 0.018 |
| UN | Unknown Ethnicity | 8.5% | 9.8% | 0.043 | 9.5% | 9.6% | 0.003 |
| 2186–5 | Not Hispanic or Latino | 88.0% | 84.8% | 0.093 | 85.2% | 85.3% | 0.001 |
| 2135–2 | Hispanic or Latino | 3.5% | 5.4% | 0.094 | 5.2% | 5.1% | 0.006 |
| 2054–5 | Black or African American | 6.4% | 12.3% | 0.203 | 10.9% | 10.8% | 0.002 |
| M | Male | 42.6% | 44.3% | 0.035 | 45.6% | 44.7% | 0.018 |
| 2131–1 | Other Race | 1.7% | 2.2% | 0.037 | 2.2% | 2.1% | 0.003 |
| 2028–9 | Asian | 5.1% | 4.6% | 0.026 | 4.9% | 4.7% | 0.011 |
| I10 | Essential (primary) hypertension | 47.6% | 43.4% | 0.085 | 42.5% | 43.0% | 0.009 |
| I12 | Hypertensive chronic kidney disease | 3.6% | 2.6% | 0.058 | 2.5% | 2.6% | 0.010 |
| I11 | Hypertensive heart disease | 2.3% | 1.6% | 0.048 | 1.5% | 1.6% | 0.009 |
| I15 | Secondary hypertension | 1.5% | 1.2% | 0.030 | 1.2% | 1.1% | 0.003 |
| I13 | Hypertensive heart and chronic kidney disease | 0.8% | 0.6% | 0.031 | 0.6% | 0.6% | 0.001 |
| E11 | Type 2 diabetes mellitus | 18.1% | 17.7% | 0.009 | 17.3% | 17.5% | 0.005 |
| E13 | Other specified diabetes mellitus | 1.7% | 1.6% | 0.002 | 1.4% | 1.6% | 0.013 |
| E10 | Type 1 diabetes mellitus | 1.7% | 1.8% | 0.009 | 1.5% | 1.8% | 0.020 |
| E78 | Disorders of lipoprotein metabolism and other lipidemias | 51.6% | 44.1% | 0.151 | 44.7% | 44.0% | 0.014 |
| I25 | Chronic ischaemic heart disease | 12.5% | 9.4% | 0.097 | 9.6% | 9.5% | 0.003 |
| I20 | Angina pectoris | 2.6% | 2.1% | 0.033 | 2.1% | 2.1% | 0.002 |
| I21 | Acute myocardial infarction | 2.3% | 2.0% | 0.017 | 1.9% | 2.0% | 0.012 |
| I48 | Atrial fibrillation and flutter | 6.7% | 4.5% | 0.095 | 4.5% | 4.6% | 0.005 |
| I50 | Heart failure | 4.4% | 3.6% | 0.039 | 3.4% | 3.6% | 0.010 |
| I67 | Other cerebrovascular diseases | 2.4% | 1.8% | 0.037 | 1.7% | 1.8% | 0.010 |
| I63 | Cerebral infarction | 2.5% | 2.2% | 0.020 | 2.1% | 2.2% | 0.006 |
| I60 | Nontraumatic subarachnoid haemorrhage | 0.2% | 0.2% | 0.007 | 0.2% | 0.1% | 0.003 |
| I62 | Other and unspecified nontraumatic intracranial haemorrhage | 0.3% | 0.2% | 0.009 | 0.2% | 0.2% | 0.004 |
| G45 | Transient cerebral ischaemic attacks and related syndromes | 2.2% | 1.7% | 0.038 | 1.6% | 1.7% | 0.006 |
| I65 | Occlusion and stenosis of precerebral arteries, | 3.4% | 2.1% | 0.078 | 2.1% | 2.2% | 0.004 |

| | | | | | | | |
|---|---|---|---|---|---|---|---|
| | not resulting in cerebral infarction | | | | | | |
| S02 | Fracture of skull and facial bones | 0.8% | 0.7% | 0.015 | 0.6% | 0.7% | 0.003 |
| C79.3 | Secondary malignant neoplasm of brain and cerebral meninges | 0.0% | 0.0% | 0.011 | 0.0% | 0.0% | <0.001 |
| C70 | Malignant neoplasm of meninges | 0.0% | 0.0% | 0.008 | 0.0% | 0.0% | <0.001 |
| C71 | Malignant neoplasm of brain | 0.1% | 0.1% | 0.001 | 0.1% | 0.1% | 0.002 |
| D32 | Benign neoplasm of meninges | 0.4% | 0.3% | 0.018 | 0.3% | 0.3% | <0.001 |
| D33 | Benign neoplasm of brain and other parts of central nervous system | 0.2% | 0.2% | 0.008 | 0.2% | 0.2% | <0.001 |
| G32 | Other degenerative disorders of nervous system in diseases classified elsewhere | 0.0% | 0.0% | 0.003 | 0.0% | 0.0% | <0.001 |
| G31 | Other degenerative diseases of nervous system, not elsewhere classified | 1.5% | 0.8% | 0.065 | 0.8% | 0.9% | 0.006 |
| F03 | Unspecified dementia | 0.8% | 0.5% | 0.034 | 0.5% | 0.5% | 0.006 |
| F06 | Other mental disorders due to known physiological condition | 0.5% | 0.4% | 0.015 | 0.4% | 0.4% | 0.005 |
| K74 | Fibrosis and cirrhosis of liver | 0.8% | 0.9% | 0.004 | 0.9% | 0.9% | 0.002 |
| F10 | Alcohol related disorders | 2.2% | 2.4% | 0.008 | 2.3% | 2.4% | 0.005 |
| S06 | Intracranial injury | 1.2% | 1.0% | 0.014 | 1.0% | 1.0% | 0.004 |
| Z00.00 | Encounter for general adult medical examination without abnormal findings | 35.2% | 28.7% | 0.139 | 27.8% | 28.9% | 0.023 |
| Z00.01 | Encounter for general adult medical examination with abnormal findings | 1.7% | 1.1% | 0.047 | 1.1% | 1.2% | 0.008 |
| Z12.11 | Encounter for screening for malignant neoplasm of colon | 20.8% | 16.6% | 0.106 | 16.2% | 16.7% | 0.013 |
| Z12.12 | Encounter for screening for malignant neoplasm of rectum | 2.1% | 2.1% | 0.003 | 1.9% | 2.1% | 0.014 |
| Z12.31 | Encounter for screening mammogram for malignant neoplasm of breast | 20.1% | 16.3% | 0.098 | 14.7% | 15.8% | 0.029 |
| R54 | Age-related physical debility | 0.1% | 0.0% | 0.022 | 0.0% | 0.0% | <0.001 |
| R26 | Abnormalities of gait and mobility | 4.7% | 3.0% | 0.092 | 2.9% | 3.0% | 0.007 |
| R29.6 | Repeated falls | 0.8% | 0.5% | 0.040 | 0.5% | 0.5% | <0.001 |
| Z91.81 | History of falling | 1.6% | 0.9% | 0.071 | 0.8% | 0.9% | 0.007 |
| Z99.3 | Dependence on wheelchair | 0.1% | 0.1% | 0.003 | 0.1% | 0.1% | 0.002 |
| R13 | Aphagia and dysphagia | 4.5% | 3.3% | 0.062 | 3.2% | 3.3% | 0.008 |
| E43 | Unspecified severe protein-calorie malnutrition | 0.2% | 0.1% | 0.016 | 0.1% | 0.1% | 0.006 |
| E44 | Protein-calorie malnutrition of moderate and mild degree | 0.2% | 0.1% | 0.023 | 0.1% | 0.1% | 0.002 |
| R64 | Cachexia | 0.1% | 0.1% | 0.002 | 0.1% | 0.1% | 0.003 |

| | | | | | | | |
|---|---|---|---|---|---|---|---|
| M62.84 | Sarcopenia | 0.0% | 0.0% | 0.010 | 0% | 0.0% | 0.020 |
| L89 | Pressure ulcer | 0.4% | 0.3% | 0.016 | 0.3% | 0.3% | 0.004 |
| N39.4 | Other specified urinary incontinence | 3.5% | 2.4% | 0.066 | 2.2% | 2.4% | 0.008 |
| R32 | Unspecified urinary incontinence | 2.9% | 1.9% | 0.060 | 1.8% | 1.9% | 0.010 |
| Z74 | Problems related to care provider dependency | 0.6% | 0.3% | 0.037 | 0.3% | 0.3% | 0.005 |
| Z75.1 | Person awaiting admission to adequate facility elsewhere | 0.0% | 0.0% | 0.007 | 0.0% | 0.0% | <0.001 |
| Z99.11 | Dependence on respirator [ventilator] status | 0.2% | 0.1% | 0.016 | 0.1% | 0.1% | 0.004 |
| Z51.5 | Encounter for palliative care | 0.1% | 0.1% | 0.019 | 0.1% | 0.1% | 0.008 |
| 90630 | Influenza virus vaccine, quadrivalent (IIV4), split virus, preservative free, for intradermal use (deprecated 2026) | 0.0% | 0.0% | 0.001 | 0.0% | 0.0% | 0.001 |
| 90653 | Influenza vaccine, inactivated (IIV), subunit, adjuvanted, for intramuscular use | 0.0% | 0% | 0.025 | 0.0% | 0% | 0.020 |
| 90656 | Influenza virus vaccine, trivalent (IIV3), split virus, preservative free, 0.5 mL dosage, for intramuscular use | 3.6% | 2.9% | 0.038 | 2.7% | 2.8% | 0.006 |
| 90658 | Influenza virus vaccine, trivalent (IIV3), split virus, 0.5 mL dosage, for intramuscular use | 5.8% | 6.0% | 0.005 | 5.4% | 5.7% | 0.013 |
| 90661 | Influenza virus vaccine, trivalent (ccIIV3), derived from cell cultures, subunit, antibiotic free, 0.5 mL dosage, for intramuscular use | 0.0% | 0.0% | 0.006 | 0.0% | 0.0% | 0.001 |
| 90662 | Influenza virus vaccine (IIV), split virus, preservative free, enhanced immunogenicity via increased antigen content, for intramuscular use | 8.2% | 3.3% | 0.210 | 3.3% | 3.5% | 0.012 |
| 90673 | Influenza virus vaccine, trivalent (RIV3), derived from recombinant DNA, hemagglutinin (HA) protein only, preservative and antibiotic free, for intramuscular use | 0.0% | 0.0% | 0.009 | 0.0% | 0.0% | <0.001 |
| 90674 | Influenza virus vaccine, quadrivalent (ccIIV4), derived from cell cultures, subunit, preservative and antibiotic free, 0.5 mL dosage, for intramuscular use | 0.1% | 0.0% | 0.030 | 0.0% | 0.0% | <0.001 |
| 90682 | Influenza virus vaccine, quadrivalent (RIV4), derived from | 0.0% | 0% | 0.019 | 0% | 0% | -- |

| | | | | | | | |
|---|---|---|---|---|---|---|---|
| | recombinant DNA, hemagglutinin (HA) protein only, preservative and antibiotic free, for intramuscular use | | | | | | |
| 90686 | Influenza virus vaccine, quadrivalent (IIV4), split virus, preservative free, 0.5 mL dosage, for intramuscular use | 8.5% | 6.2% | 0.089 | 6.0% | 6.3% | 0.011 |
| 90688 | Influenza virus vaccine, quadrivalent (IIV4), split virus, 0.5 mL dosage, for intramuscular use | 4.6% | 4.3% | 0.011 | 4.1% | 4.2% | 0.002 |
| 90689 | Influenza virus vaccine, quadrivalent (IIV4), inactivated, adjuvanted, preservative free, 0.25 mL dosage, for intramuscular use | 0% | 0% | -- | 0% | 0% | -- |
| 90756 | Influenza virus vaccine, quadrivalent (ccIIV4), derived from cell cultures, subunit, antibiotic free, 0.5 mL dosage, for intramuscular use | 0% | 0% | -- | 0% | 0% | -- |
| G0008 | Administration of influenza virus vaccine | 12.9% | 7.7% | 0.172 | 7.3% | 7.7% | 0.013 |
| 99386 | Initial comprehensive preventive medicine evaluation and management of an individual including an age and gender appropriate history, examination, counseling/anticipatory guidance/risk factor reduction interventions, and the ordering of laboratory/diagnostic procedures, new patient; 40–64 years | 2.9% | 4.0% | 0.059 | 3.9% | 3.9% | <0.001 |
| 99387 | Initial comprehensive preventive medicine evaluation and management of an individual including an age and gender appropriate history, examination, counseling/anticipatory guidance/risk factor reduction interventions, and the ordering of laboratory/diagnostic procedures, new patient; 65 years and older | 0.9% | 0.6% | 0.036 | 0.5% | 0.6% | 0.012 |
| 99396 | Periodic comprehensive preventive medicine reevaluation and management of an individual including an age and gender appropriate history, examination, | 12.2% | 15.9% | 0.106 | 15.2% | 15.5% | 0.010 |

| | | | | | | | |
|---|---|---|---|---|---|---|---|
| | counseling/anticipatory guidance/risk factor reduction interventions, and the ordering of laboratory/diagnostic procedures, established patient; 40–64 years | | | | | | |
| 99397 | Periodic comprehensive preventive medicine reevaluation and management of an individual including an age and gender appropriate history, examination, counseling/anticipatory guidance/risk factor reduction interventions, and the ordering of laboratory/diagnostic procedures, established patient; 65 years and older | 7.3% | 3.0% | 0.196 | 3.1% | 3.1% | 0.005 |
| G0402 | Initial preventive physical examination; face-to-face visit, services limited to new beneficiary during the first 12 months of medicare enrollment | 1.4% | 0.5% | 0.098 | 0.5% | 0.5% | 0.003 |
| G0438 | Annual wellness visit; includes a personalized prevention plan of service (pps), initial visit | 4.5% | 1.6% | 0.173 | 1.5% | 1.6% | 0.007 |
| G0439 | Annual wellness visit, includes a personalized prevention plan of service (pps), subsequent visit | 8.6% | 2.4% | 0.279 | 2.3% | 2.5% | 0.007 |
| G0468 | Federally qualified health center (fqhc) visit, ippe or awv; a fqhc visit that includes an initial preventive physical examination (ippe) or annual wellness visit (awv) and includes a typical bundle of medicare-covered services that would be furnished per diem to a patient receiving an ippe or awv | 0% | 0% | -- | 0% | 0% | -- |
| 81528 | Oncology (colorectal) screening, quantitative real-time target and signal amplification of 10 DNA markers (KRAS mutations, promoter methylation of NDRG4 and BMP3) and fecal hemoglobin, utilizing stool, algorithm reported as a positive or negative result | 0.0% | 0.0% | 0.010 | 0% | 0.0% | 0.020 |
| 82270 | Blood, occult, by peroxidase activity (eg, guaiac), qualitative; | 2.2% | 2.0% | 0.014 | 1.9% | 1.9% | 0.005 |

| | | | | | | | |
|---|---|---|---|---|---|---|---|
| | feces, consecutive collected specimens with single determination, for colorectal neoplasm screening (ie, patient was provided 3 cards or single triple card for consecutive collection) | | | | | | |
| 00812 | Anesthesia for lower intestinal endoscopic procedures, endoscope introduced distal to duodenum; screening colonoscopy | 0.1% | 0% | 0.054 | 0.0% | 0% | 0.020 |
| G0104 | Colorectal cancer screening; flexible sigmoidoscopy | 0.1% | 0.0% | 0.033 | 0.0% | 0.0% | <0.001 |
| G0106 | Colorectal cancer screening; alternative to g0104, screening sigmoidoscopy, barium enema (deprecated 2026) | 0% | 0% | -- | 0% | 0% | -- |
| G0105 | Colorectal cancer screening; colonoscopy on individual at high risk | 1.2% | 0.6% | 0.060 | 0.6% | 0.6% | 0.005 |
| G0120 | Colorectal cancer screening; alternative to g0105, screening colonoscopy, barium enema. (deprecated 2026) | 0% | 0% | -- | 0% | 0% | -- |
| G0121 | Colorectal cancer screening; colonoscopy on individual not meeting criteria for high risk | 1.6% | 1.1% | 0.038 | 1.1% | 1.1% | 0.008 |
| G0328 | Colorectal cancer screening; fecal occult blood test, immunoassay, 1–3 simultaneous | 0.9% | 0.4% | 0.060 | 0.4% | 0.4% | 0.008 |
| 77067 | Screening mammography, bilateral (2-view study of each breast), including computer-aided detection (CAD) when performed | 12.7% | 5.9% | 0.235 | 6.3% | 6.1% | 0.008 |
| 77063 | Screening digital breast tomosynthesis, bilateral (List separately in addition to code for primary procedure) | 8.3% | 4.5% | 0.156 | 4.2% | 4.5% | 0.017 |
| G0202 | Screening mammography, bilateral (2-view study of each breast), including computer-aided detection (cad) when performed (deprecated 2017) | 12.4% | 11.6% | 0.028 | 10.0% | 10.7% | 0.026 |
| CN400 | ANTICONVULSANTS | 13.6% | 11.4% | 0.068 | 11.1% | 11.3% | 0.008 |
| CN600 | ANTIDEPRESSANTS | 22.5% | 19.3% | 0.081 | 18.7% | 19.3% | 0.014 |
| CN900 | CNS MEDICATIONS,OTHER | 13.5% | 10.7% | 0.086 | 10.4% | 10.7% | 0.009 |
| CN700 | ANTIPSYCHOTICS | 4.4% | 3.8% | 0.029 | 3.7% | 3.8% | 0.008 |
| 88 | FLU | 53.4% | 51.6% | 0.038 | 51.6% | 51.3% | 0.005 |

| | | | | | | | |
|---|---|---|---|---|---|---|---|
| 188 | ZOSTER | 0.3% | 0.1% | 0.058 | 0.7% | 0.1% | 0.105 |
| 152 | PneumoPCV | 36.8% | 23.6% | 0.291 | 24.7% | 24.3% | 0.008 |

All 107 characteristics displayed by the TriNetX platform for the primary analysis, before and after 1:1 matching. Values are percentages of each cohort unless the characteristic is continuous. Before matching the cohorts comprised 123,211 and 50,659 patients; after matching, 48,535 per cohort. Supplementary Data 1 marks the 95 characteristics that entered the propensity model and gives the balance tables of the other six executed models.

**Abbreviations:** SMD, standardized mean difference.

Supplementary Table 3. Negative-control outcomes and surveillance probes in the extension analyses

| Panel | Outcome | 2018 events/at risk | 2017 events/at risk | Risk ratio (95% CI) | Hazard ratio (95% CI) | Log-rank P | PH test P |
|---|---|---|---|---|---|---|---|
| Capture-robust | Acute appendicitis (K35) | 177/44,268 | 158/44,270 | 1.120 (0.904–1.388) | 1.142 (0.922–1.415) | 0.224 | 0.217 |
| Capture-robust | Acute cholecystitis (K81) | 482/44,093 | 528/44,096 | 0.913 (0.807–1.032) | 0.932 (0.823–1.054) | 0.260 | 0.203 |
| Capture-robust | Inguinal hernia (K40) | 1,329/43,553 | 1,367/43,505 | 0.971 (0.902–1.046) | 0.992 (0.920–1.070) | 0.838 | 0.378 |
| Capture-robust | Diverticular disease (K57) | 6,512/39,844 | 6,892/39,997 | 0.948 (0.920–0.978) | 0.966 (0.934–0.999) | 0.045 | 0.096 |
| Capture-robust | Otitis externa (H60) | 1,062/43,566 | 1,088/43,596 | 0.977 (0.899–1.062) | 0.996 (0.915–1.084) | 0.929 | 0.381 |
| Capture-robust | Plantar fasciitis (M72.2) | 1,325/43,126 | 1,388/43,217 | 0.957 (0.888–1.030) | 0.974 (0.903–1.050) | 0.492 | 0.017 |
| Capture-robust | Urinary tract calculus (N20–N23) | 2,268/42,418 | 2,388/42,493 | 0.951 (0.900–1.006) | 0.970 (0.916–1.028) | 0.306 | 0.585 |
| Capture-robust | Retinal detachment (H33) | 405/43,999 | 422/44,082 | 0.962 (0.840–1.101) | 0.979 (0.855–1.123) | 0.766 | 0.259 |
| Capture-robust | Mechanical intestinal obstruction (K56.2, K56.6, K56.7) | 977/43,979 | 999/44,031 | 0.979 (0.897–1.068) | 1.001 (0.917–1.093) | 0.980 | 0.633 |
| Surveillance or confounding probe | Ingrowing nail (L60.0) | 899/46,068 | 857/46,150 | 1.051 (0.958–1.153) | 1.073 (0.977–1.178) | 0.139 | 0.317 |
| Surveillance or confounding probe | Hordeolum or chalazion (H00) | 791/46,061 | 754/46,101 | 1.050 (0.951–1.159) | 1.072 (0.970–1.184) | 0.173 | 0.809 |
| Surveillance or confounding probe | Palmar fascial fibromatosis (M72.0) | 467/46,337 | 449/46,371 | 1.041 (0.915–1.184) | 1.062 (0.933–1.209) | 0.360 | 0.833 |
| Surveillance or confounding probe | Actinic keratosis (L57.0) | 2,971/44,094 | 2,928/44,585 | 1.026 (0.977–1.078) | 1.049 (0.997–1.104) | 0.068 | 0.076 |
| Surveillance or confounding probe | Skin cancer (C43–C44) | 2,493/44,743 | 2,473/45,017 | 1.014 (0.961–1.071) | 1.037 (0.981–1.096) | 0.201 | 0.776 |
| Surveillance or confounding probe | Acute pancreatitis (K85) | 377/46,308 | 415/46,307 | 0.908 (0.791–1.044) | 0.926 (0.806–1.065) | 0.283 | 0.877 |

Capture-robust controls (44,370 matched pairs; largest post-match SMD 0.022) are acute or mechanical conditions that neither vaccine should affect; surveillance and confounding probes (46,569 pairs; largest post-match SMD 0.024) are conditions whose recording depends on care contact. Both panels were defined before results, run on days 1 through 2,555 with prior-outcome exclusion, and used for falsification only, because fewer than the prespecified minimum of 20 controls were available for empirical calibration. Eight of nine capture-robust risk-ratio intervals include 1; all six probe intervals include 1. The epilepsy reference estimate in the same runs was HR 0.949 (95% CI, 0.842–1.069) and 0.915 (95% CI, 0.813–1.030), respectively (Supplementary Table 6).

**Abbreviations:** CI, confidence interval; PH, proportional hazards; SMD, standardized mean difference.

Supplementary Table 4. Estimates across progressively adjusted propensity models

| Outcome | 39 characteristics (as executed) | 56 characteristics (+ frailty) | 78 characteristics (+ preventive care) | 95 characteristics (primary) |
| --- | --- | --- | --- | --- |
| Epilepsy | 0.874 (0.778–0.982) | 0.888 (0.792–0.996) | 0.896 (0.799–1.006) | 0.884 (0.788–0.993) |
| Epilepsy or seizures | 0.913 (0.838–0.994) | 0.937 (0.862–1.019) | 0.946 (0.869–1.030) | 0.936 (0.859–1.019) |
| Herpes zoster (positive control) | 0.811 (0.746–0.882) | 0.787 (0.725–0.853) | 0.752 (0.692–0.818) | 0.732 (0.673–0.796) |
| Acute-condition composite (negative control) | 1.023 (0.955–1.095) | 1.038 (0.971–1.109) | 0.989 (0.924–1.058) | 0.981 (0.916–1.050) |
| All-cause mortality | 0.890 (0.845–0.937) | 0.898 (0.853–0.945) | 0.915 (0.869–0.963) | 0.902 (0.857–0.950) |
| Cerebral infarction | 0.878 (0.824–0.935) | 0.884 (0.831–0.940) | 0.897 (0.843–0.955) | 0.927 (0.871–0.986) |
| Dementia or delirium | 0.884 (0.828–0.944) | 0.870 (0.815–0.928) | 0.888 (0.833–0.948) | 0.908 (0.851–0.969) |
| Skin cancer (second negative control) | 1.066 (1.010–1.126) | 1.087 (1.031–1.146) | 1.063 (1.008–1.121) | 1.026 (0.972–1.083) |
| Matched pairs | 47,746 | 49,970 | 48,561 | 48,535 |

Values are hazard ratios (95% confidence intervals) for day 1 through day 2,555. The 39-characteristic model is the first executed model. The 56-characteristic model adds claims-based frailty markers to it; the 78-characteristic model adds markers of preventive-care contact to it; the 95-characteristic model adds both and is the primary analysis. As adjustment increases, the positive control moves monotonically further from the null and the negative control stays close to it, while mortality, cerebral infarction and dementia or delirium remain below 1. Skin cancer, a detection-sensitive negative control, is above 1 in the three less adjusted models and near unity in the primary model.

**Abbreviations:** CI, confidence interval.

Supplementary Table 5. Frailty-augmented matching, 56 characteristics

| Outcome | As executed, 39 characteristics | Frailty-augmented, 56 characteristics | Events, 2018 vs 2017 |
| --- | --- | --- | --- |
| Epilepsy | 0.874 (0.778–0.982) | 0.888 (0.792–0.996) | 549 vs 627 |
| Epilepsy or seizures | 0.913 (0.838–0.994) | 0.937 (0.862–1.019) | 1,051 vs 1,137 |
| Herpes zoster | 0.811 (0.746–0.882) | 0.787 (0.725–0.853) | 1,023 vs 1,319 |
| Acute-condition composite | 1.023 (0.955–1.095) | 1.038 (0.971–1.109) | 1,759 vs 1,724 |
| All-cause mortality | 0.890 (0.845–0.937) | 0.898 (0.853–0.945) | 2,806 vs 3,177 |
| Cerebral infarction | 0.878 (0.824–0.935) | 0.884 (0.831–0.940) | 1,877 vs 2,149 |
| Dementia or delirium | 0.884 (0.828–0.944) | 0.870 (0.815–0.928) | 1,692 vs 1,970 |
| Skin cancer | 1.066 (1.010–1.126) | 1.087 (1.031–1.146) | 2,839 vs 2,686 |

Values are hazard ratios (95% confidence intervals). As executed: 47,746 matched pairs. Frailty-augmented: 49,970 matched pairs, with all 17 added frailty markers balanced to a standardized mean difference of 0.010 or below. Before matching the

2018 cohort had a higher recorded prevalence of the frailty markers, an imbalance that could have concealed a protective association if it reflected poorer health.

**Abbreviations:** CI, confidence interval.

Supplementary Table 6. Analyses of October 2026 (TriNetX study 404683, October 6 and 7, 2026)

| Analysis | Matched pairs (largest post-match SMD) | Outcome | Window, days | 2018 events/at risk | 2017 events/at risk | Risk ratio (95% CI) | Hazard ratio (95% CI) | Log-rank P | PH test P |
|---|---|---|---|---|---|---|---|---|---|
| Repeated primary comparison | 53,142 (0.028) | Epilepsy (G40) | 1–2,555 | 587/53,132 | 661/53,132 | 0.888 (0.795–0.992) | 0.903 (0.808–1.009) | 0.073 | 0.859 |
| Interval analysis | 51,336 (0.021) | Epilepsy (G40) | 1–30 | Suppressed (small counts) | — | — | — | — | — |
| Interval analysis | 53,142 (0.028) | Epilepsy (G40) | 31–365 | 80/53,128 | 88/53,128 | 0.909 (0.672–1.230) | 0.910 (0.673–1.232) | 0.543 | 0.272 |
| Interval analysis | 53,142 (0.028) | Epilepsy (G40) | 366–1,260 | 188/53,048 | 225/53,040 | 0.835 (0.689–1.014) | 0.841 (0.693–1.021) | 0.080 | 0.454 |
| Interval analysis | — | Epilepsy (G40) | 1,260–2,555 | No result returned by the platform | — | — | — | — | — |
| Outcome-specificity panel | 56,920 (0.023) | Epilepsy (G40) | 1–2,555 | 642/56,908 | 726/56,905 | 0.884 (0.796–0.983) | 0.899 (0.808–0.999) | 0.049 | 0.927 |
| | | Epilepsy excluding G40.5 | 1–2,555 | 632/56,910 | 719/56,906 | 0.879 (0.790–0.977) | 0.893 (0.803–0.994) | 0.038 | 0.993 |
| | | New antiseizure-medication initiation | 1–2,555 | 2,739/55,155 | 2,818/55,097 | 0.971 (0.922–1.022) | 0.986 (0.936–1.040) | 0.611 | 0.198 |
| | | Status epilepticus | 1–2,555 | 90/56,918 | 119/56,918 | 0.756 (0.575–0.994) | 0.770 (0.586–1.012) | 0.061 | 0.746 |
| | | EEG after index | 1–2,555 | 997/56,920 | 1,121/56,920 | 0.889 (0.817–0.968) | 0.904 (0.830–0.985) | 0.021 | 0.422 |
| Diagnostic-channel panel | 42,444 (0.023) | Epilepsy (G40) | 1–2,555 | 495/42,441 | 542/42,435 | 0.913 (0.809–1.031) | 0.929 (0.823–1.050) | 0.238 | 0.887 |
| | | Delirium (F05) | 1–2,555 | 420/42,397 | 474/42,374 | 0.886 (0.777–1.009) | 0.906 (0.794–1.033) | 0.140 | 0.461 |
| | | EEG after index | 1–2,555 | 724/42,444 | 775/42,444 | 0.934 (0.845–1.033) | 0.951 (0.859–1.052) | 0.332 | 0.917 |
| | | Head CT after index | 1–2,555 | 6,780/42,444 | 7,250/42,444 | 0.935 (0.907 | 0.947 (0.917 | 0.001 | 0.424 |

| | | | | | | | | | |
|---|---|---|---|---|---|---|---|---|---|
| | | | | | | –0.964) | –0.979) | | |
| | | Brain MRI after index | 1–2,555 | 5,075/42,444 | 5,058/42,444 | 1.003 (0.967–1.041) | 1.024 (0.985–1.064) | 0.237 | 0.606 |
| Lagged cognitive outcomes | 40,294 (0.024) | Epilepsy (G40) | 366–2,555 | 371/40,217 | 428/40,211 | 0.867 (0.755–0.995) | 0.885 (0.770–1.017) | 0.085 | 0.851 |
| | | Delirium (F05) | 366–2,555 | 340/40,211 | 414/40,184 | 0.821 (0.712–0.947) | 0.841 (0.729–0.971) | 0.018 | 0.044 |
| | | Dementia (F01–F03 or G30) | 366–2,555 | 1,117/39,862 | 1,235/39,759 | 0.902 (0.833–0.977) | 0.924 (0.852–1.002) | 0.055 | 0.148 |
| Technical two-outcome check (not prespecified) | 48,864 (0.029) | Epilepsy (G40) | 1–2,555 | 564/48,858 | 626/48,853 | 0.901 (0.805–1.009) | 0.917 (0.818–1.027) | 0.134 | 0.440 |
| | | Delirium (F05) | 1–2,555 | 426/48,803 | 539/48,786 | 0.790 (0.696–0.897) | 0.807 (0.710–0.916) | <0.001 | 0.179 |
| Capture-robust negative controls | 44,370 (0.022) | Epilepsy (G40) | 1–2,555 | 522/44,365 | 561/44,360 | 0.930 (0.826–1.047) | 0.949 (0.842–1.069) | 0.389 | 0.373 |
| Surveillance and confounding probes | 46,569 (0.024) | Epilepsy (G40) | 1–2,555 | 521/46,564 | 581/46,557 | 0.897 (0.797–1.008) | 0.915 (0.813–1.030) | 0.139 | 0.543 |
| One-year diagnostic-intensity model (93 characteristics) | 56,909 (0.019) | Epilepsy (G40) | 1–2,555 | 654/56,897 | 716/56,895 | 0.913 (0.822–1.015) | 0.927 (0.834–1.031) | 0.161 | 0.655 |
| Without the product-specific procedure code | 41,303 (0.025) | Epilepsy (G40) | 1–2,555 | 495/41,297 | 529/41,294 | 0.936 (0.828–1.057) | 0.956 (0.846–1.081) | 0.473 | 0.331 |
| Without the product-specific procedure code | 43,749 (0.023) | Cerebral infarction (I63) | 1–2,555 | 1,668/42,802 | 1,965/42,786 | 0.849 (0.796–0.904) | 0.866 (0.811–0.924) | <0.001 | 0.351 |
| With the product-specific procedure code (CPT 90750 vs CPT 90736) | 5,040 (0.063) | Epilepsy (G40) | 1–2,555 | 38/5,034 | 51/5,039 | 0.746 (0.491–1.133) | 0.755 (0.496–1.150) | 0.189 | 0.367 |
| Age 60–75 years at the index event | 52,158 (0.023) | Epilepsy (G40) | 1–2,555 | 588/52,152 | 642/52,145 | 0.916 (0.819–1.023) | 0.933 (0.834–1.044) | 0.226 | 0.811 |
| Tdap 2018 vs 2017 | 74,383 (0.021) | Epilepsy (G40) | 1–2,555 | 1,123/74,292 | 1,193/74,280 | 0.941 (0.868–1.020) | 0.973 (0.897–1.056) | 0.516 | 0.134 |
| Tdap 2017 vs 2016 | 65,112 (0.018) | Epilepsy (G40) | 1–2,555 | 1,048/65,023 | 1,065/65,036 | 0.984 (0.904–1.071) | 1.008 (0.926–1.098) | 0.847 | 0.894 |

| | | | | | | | | | |
|---|---|---|---|---|---|---|---|---|---|
| Zoster vaccinees 2017 vs 2016 (both live vaccine) | 51,062 (0.020) | Epilepsy (G40) | 1–2,555 | 619/51,049 | 570/51,048 | 1.086 (0.970–1.216) | 1.102 (0.984–1.235) | 0.093 | 0.535 |
| All-cause mortality (standalone) | 57,085 (0.025) | All-cause mortality | 1–2,555 | 3,333/57,085 | 3,744/57,085 | 0.890 (0.851–0.931) | 0.909 (0.868–0.953) | <0.001 | 0.154 |
| All-cause mortality (standalone) | 57,085 (0.025) | All-cause mortality | 366–2,555 | 3,125/57,085 | 3,531/57,085 | 0.885 (0.845–0.927) | 0.905 (0.863–0.950) | <0.001 | 0.220 |
| All-cause mortality (standalone) | 41,345 (0.025) | All-cause mortality | 31–365 | 140/41,345 | 136/41,345 | 1.029 (0.813–1.303) | 1.031 (0.814–1.305) | 0.800 | 0.326 |
| All-cause mortality (standalone) | 41,392 (0.022) | All-cause mortality | 1–30 | Suppressed (small counts) | — | — | — | — | — |
| Two multi-outcome runs including the death term (cognitive panel days 366–2,555; diagnostic-channel panel) | — | Dementia, delirium, EEG, CT, MRI with all-cause death | — | No result returned by the platform | — | — | — | — | — |
| Two-outcome stroke run (epilepsy and cerebral infarction, cohorts without the procedure code) | — | Epilepsy; cerebral infarction | 1–2,555 | Timed out; no result | — | — | — | — | — |

All analyses compare zoster vaccinees of April to September 2018 with those of April to September 2017 unless stated otherwise (Tdap and placebo-era rows). Cohorts were matched 1:1 on the 90 of 95 characteristics that rendered in the network data of October 2026 (one-year diagnostic-intensity model: 93 characteristics). Matched pairs and the largest post-match standardized mean difference are read from each export's baseline table; the platform re-matched the cohorts at each outcome run, so pair counts differ between analyses. Prior-outcome exclusion applied to all diagnosis and medication outcomes and was not applied to EEG, CT or MRI. Suppressed and non-returned results are not zero events. Estimates are descriptive and unadjusted for multiplicity.

**Abbreviations:** CI, confidence interval; CT, computed tomography; EEG, electroencephalography; MRI, magnetic resonance imaging; PH, proportional hazards; SMD, standardized mean difference; Tdap, tetanus, diphtheria and pertussis vaccine.

Supplementary Table 7. Inventory of executed and planned analyses

| Analysis | Executed | Model and data extraction | Matched pairs | Outcomes (window if not day 1–2,555) | Status |
|---|---|---|---|---|---|
| 39-characteristic model (first executed) | August 30, 2026 | Seizure/Epilepsy Incidence_US_1.11; 39 | 47,746 | All nine outcome | Complete |

| | | | | | |
|---|---|---|---|---|---|
| | | characteristics; 70 HCOs queried | | s, day 1–2,555, plus interval reports (days 31–365, 366–1,260, 1,260–2,555) | |
| Primary model | September 1, 2026 | Seizure/Epilepsy Incidence_US_1.11_FRAILTY_HEALTH; 95 characteristics; 70 HCOs | 48,535 | All nine outcomes, day 1–2,555 | Complete |
| Frailty-augmented model | September 1, 2026 | Seizure/Epilepsy Incidence_US_1.1_FRAILTY; 56 characteristics | 49,970 | All nine outcomes | Complete |
| Preventive-care model | September 1, 2026 | Seizure/Epilepsy Incidence_US_1.11_HEALTH; 78 characteristics | 48,561 | All nine outcomes | Complete |
| Tdap secular-trend control | September 1, 2026 | Seizure/Epilepsy Incidence_US_1.11 Tdap; 39 characteristics; 71 HCOs | 119,754 | Seven outcomes | Complete |
| Tdap control without zoster vaccination at any time | September 1, 2026 | Seizure/Epilepsy Incidence_US_1.11 Tdap_NoRZV; 39 characteristics | 77,889 | Seven outcomes | Complete |
| Age 60–75 years (most recent age) | September 1, 2026 | Seizure/Epilepsy Incidence_US_1.11_60-75; 39 characteristics | 32,479 | Eight outcomes | Complete |
| MS_RZVEPI_UPD_BASE_95PS_D01_2555 | October 7, 2026 | Refreshed data; 90 of 95 characteristics | 53,142 | Epilepsy (G40) | Complete; HCO warning where flagged in export |
| MS_RZVEPI_UPD_95PS_D01_30 | October 7, 2026 | Refreshed data; 90 of 95 characteristics | 51,336 | Epilepsy (G40) (1–30) | Suppressed (small counts) |
| MS_RZVEPI_UPD_95PS_D31_365 | October 7, 2026 | Refreshed data; 90 of 95 characteristics | 53,142 | Epilepsy (G40) (31–365) | Complete; HCO warning where flagged in export |
| MS_RZVEPI_UPD_95PS_D366_1260 | October 7, 2026 | Refreshed data; 90 of 95 characteristics | 53,142 | Epilepsy (G40) (366–1,260) | Complete; HCO warning where flagged in export |
| MS_RZVEPI_UPD_95PS_SPEC | October 7, 2026 | Refreshed data; 90 of 95 characteristics | 56,920 | Epilepsy (G40); Epilepsy excluding G40.5; New antiseizure-medication initiation; Status epilepticus; EEG after index | Complete; HCO warning where flagged in export |
| MS_RZVEPI_UPD_95PS_CHANNEL_TESTS_NODEATH | October 7, 2026 | Refreshed data; 90 of 95 characteristics | 42,444 | Epilepsy (G40); Delirium (F05); EEG after | Complete; HCO warning where flagged in export |

| | | | | | |
|---|---|---|---|---|---|
| | | | | index; Head CT after index; Brain MRI after index | |
| MS_RZVEPI_UPD_95PS_COG_D366_2555_NODEATH | October 7, 2026 | Refreshed data; 90 of 95 characteristics | 40,294 | Epilepsy (G40) (366–2,555); Delirium (F05) (366–2,555); Dementia (F01–F03 or G30) (366–2,555) | Complete; HCO warning where flagged in export |
| MS_RZVEPI_UPD_TECH_G40_F05_CHECK | October 7, 2026 | Refreshed data; 90 of 95 characteristics | 48,864 | Epilepsy (G40); Delirium (F05) | Complete; HCO warning where flagged in export |
| MS_RZVEPI_UPD_95PS_NCO_A | October 7, 2026 | Refreshed data; 90 of 95 characteristics | 44,370 | Epilepsy (G40); Acute appendicitis (K35); Acute cholecystitis (K81); Inguinal hernia (K40); Diverticular disease (K57); Otitis externa (H60); Plantar fasciitis (M72.2); Urinary tract calculus (N20–N23); Retinal detachment (H33); Mechanical intestinal obstruction (K56.2, K56.6, K56.7) | Complete; HCO warning where flagged in export |
| MS_RZVEPI_UPD_95PS_NCO_PROBES | October 7, 2026 | Refreshed data; 90 of 95 characteristics | 46,569 | Epilepsy (G40); Ingrowing nail (L60.0); | Complete; HCO warning where flagged in export |

| | | | | | |
|---|---|---|---|---|---|
| | | | | Hordeolum or chalazion (H00); Palmar fascial fibromatosis (M72.0); Actinic keratosis (L57.0); Skin cancer (C43–C44); Acute pancreatitis (K85) | |
| MS_RZVEPI_UPD_1YDX_D01_2555 | October 7, 2026 | Refreshed data; 90 of 95 characteristics (93, one-year window) | 56,909 | Epilepsy (G40) | Complete; HCO warning where flagged in export |
| MS_RZVEPI_UPD_GENERIC_ONLY_95PS_D01_2555 | October 6–7, 2026 | Refreshed data; 90 of 95 characteristics | 41,303 | Epilepsy (G40) | Complete; HCO warning where flagged in export |
| MS_RZVEPI_UPD_STROKE_ONLY_95PS_D01_2555 | October 6–7, 2026 | Refreshed data; 90 of 95 characteristics | 43,749 | Cerebral infarction (I63) | Complete; HCO warning where flagged in export |
| MS_RZVEPI_UPD_CPTPRODUCT_95PS_D01_2555 | October 6–7, 2026 | Refreshed data; 90 of 95 characteristics | 5,040 | Epilepsy (G40) | Complete; HCO warning where flagged in export |
| MS_RZVEPI_UPD_AGE60_75_EVENT_95PS_D01_2555 | October 6–7, 2026 | Refreshed data; 90 of 95 characteristics | 52,158 | Epilepsy (G40) | Complete; HCO warning where flagged in export |
| MS_RZVEPI_UPD_TDAP_95PS_D01_2555 | October 6–7, 2026 | Refreshed data; 90 of 95 characteristics | 74,383 | Epilepsy (G40) | Complete; HCO warning where flagged in export |
| MS_RZVEPI_UPD_TDAP2017_VS2016_95PS_D01_2555 | October 6–7, 2026 | Refreshed data; 90 of 95 characteristics | 65,112 | Epilepsy (G40) | Complete; HCO warning where flagged in export |
| MS_RZVEPI_UPD_ZOSTER2017_VS2016_95PS_D01_2555 | October 6–7, 2026 | Refreshed data; 90 of 95 characteristics | 51,062 | Epilepsy (G40) | Complete; HCO warning where flagged in export |
| MS_RZVEPI_UPD_DEATH_95PS_D01_2555 | October 6–7, 2026 | Refreshed data; 90 of 95 characteristics | 57,085 | All-cause mortality | Complete; HCO warning where flagged in export |
| MS_RZVEPI_UPD_DEATH_95PS_D366_2555 | October 6–7, 2026 | Refreshed data; 90 of 95 characteristics | 57,085 | All-cause mortality (366–2,555) | Complete; HCO warning where flagged in export |
| MS_RZVEPI_UPD_DEATH_95PS_D31_365 | October 6–7, 2026 | Refreshed data; 90 of 95 characteristics | 41,345 | All-cause mortality (31–365) | Complete; HCO warning where flagged in export |
| MS_RZVEPI_UPD_DEATH_95PS_D01_30 | October 6–7, 2026 | Refreshed data; 90 of 95 characteristics | 41,392 | All-cause mortality (1–30) | Suppressed (small counts) |
| MS_RZVEPI_UPD_95PS_D1260_2555 | October 7, 2026 | Refreshed data; 90 of 95 characteristics | — | Epilepsy (G40), days | No result returned by the platform |

| | | | | | |
|---|---|---|---|---|---|
| | | | | 1,260–2,555 | |
| Multi-outcome runs including the death term (2) | October 6–7, 2026 | Refreshed data | — | Outcomes combined with 'Deceased' | No result returned; mortality re-run as standalone outcome |
| Established-care restriction | November 14, 2026 | 90 characteristics; visit 365–730 days before index | 34,055 | Nine outcomes; mortality and epilepsy or death | Complete (the October draft was not executed because it combined terms with AND) |
| Interval-specific Tdap calibration | — | Planned | — | Epilepsy by interval | Not executed |
| MS_RZVEPI_V39_BASE_F1 and _F2 | November 14, 2026 | 90 characteristics; refresh November 14, 11:54 am; 78 HCOs online | 56,347 | Nine outcomes; mortality and epilepsy or death | Complete |
| MS_RZVEPI_V39_BASE_W031_365, _W366_1260 and _W1260_2555 (F1 and DEATH) | November 14, 2026 | As above | 56,347 | Nine outcomes and all-cause mortality in each window | Complete |
| MS_RZVEPI_V39_TDAP_F1 and _F2 | November 14, 2026 | As above; Tdap cohorts | 72,102 | Nine outcomes; mortality and epilepsy or death | Complete |
| MS_RZVEPI_V39_ZOS2018_VS2016_F1 and _F2 | November 14, 2026 | As above | 52,974 | Nine outcomes; mortality and | Complete |

| | | | | | |
|---|---|---|---|---|---|
| | | | | epilepsy or death | |
| MS_RZVEPI_V39_ESTCARE_F1 and _F2 | November 14, 2026 | As above | 34,055 | Nine outcomes; mortality and epilepsy or death | Complete |
| MS_RZVEPI_V39_AGE60_75_F1 and _F2 | November 14, 2026 | As above | 51,586 | Nine outcomes; mortality and epilepsy or death | Complete |
| MS_RZVEPI_V39_ZOS2017_VS2016_F1 and _F2 | November 15, 2026 | 90 characteristics; refresh November 14, 11:44 pm; 78 HCOs online | 51,138 | Nine outcomes; mortality and epilepsy or death | Complete; F2 repeated once after an incomplete run |
| MS_RZVEPI_V39_NOSTRDEM_F1 and _F2 | November 15, 2026 | As above | 54,376 | Nine outcomes; mortality and epilepsy or death | Complete; F1 repeated once after an incomplete run |
| MS_RZVEPI_V39_CZ83_F1 and _F2 | November 15, 2026 | 83 covariates of the cardiovascular analysis (82 displayed); refresh as above | 57,552 and 57,548 | Nine outcomes; mortality and epilepsy or death | Complete |
| MS_RZVEPI_V39_BASE_F1 and _F2 (same-day reference) | November 15, 2026 | 90 characteristics; refresh November 14, 11:44 pm; 77 HCOs online | 54,405 | Nine outcomes; mortality and epilepsy or | Complete after two (F1) and one (F2) incomplete attempts, |

| | | | | | |
|---|---|---|---|---|---|
| | | | | death | which were not used |
| MS_RZVEPI_V39_PRODUCT_CPTRX_F1 and _F2 | November 15, 2026 | As above; product-confirmed cohorts | 51,347 | Nine outcomes; mortality and epilepsy or death | Complete after two incomplete attempts each, which were not used |
| Characteristics check of zoster-vaccine records before index | November 15, 2026 | Characteristics step of MS_RZVEPI_V39_BASE_F1 and of the primary analysis (study 394890) | — | Six zoster-vaccine terms before index | Complete (Supplementary Table 12) |
| Product-confirmed cohorts with CVX 121 or CVX 187 | — | Planned | — | — | Not executable (terms not offered by the platform) |

Original analyses were executed as named Compare Outcomes reports in TriNetX study 394890; analyses of October and November 2026 in study 404683. The platform re-matches the cohorts at each run, so matched pairs differ between runs. Suppressed results (day 1–30 windows) reflect the platform's small-cell rule and are not zero events. Dates of the October analyses are taken from the export file names, those of November from the export Read_Me files.

**Abbreviations:** HCO, healthcare organization.

Supplementary Table 8. Age-restricted analysis, 60 to 75 years in both cohorts (39-characteristic model)

| Outcome | 39-characteristic analysis, HR (95% CI) | Age-restricted, HR (95% CI) | Events, 2018 vs 2017 |
|---|---|---|---|
| Epilepsy | 0.874 (0.778–0.982) | 0.961 (0.827–1.117) | 331 vs 351 |
| Epilepsy or seizures | 0.913 (0.838–0.994) | 0.968 (0.867–1.082) | 613 vs 645 |
| Herpes zoster | 0.811 (0.746–0.882) | 0.860 (0.773–0.956) | 624 vs 741 |
| Acute-condition composite | 1.023 (0.955–1.095) | 1.038 (0.956–1.126) | 1,163 vs 1,144 |
| All-cause mortality | 0.890 (0.845–0.937) | 0.921 (0.852–0.994) | 1,230 vs 1,365 |
| Cerebral infarction | 0.878 (0.824–0.935) | 0.926 (0.847–1.011) | 934 vs 1,026 |
| Dementia or delirium | 0.884 (0.828–0.944) | 0.950 (0.849–1.063) | 585 vs 629 |
| Skin cancer | 1.066 (1.010–1.126) | 1.032 (0.964–1.105) | 1,639 vs 1,634 |

39-characteristic analysis: 47,746 matched pairs, mean age at index 65.4 years. Age-restricted: 32,479 matched pairs, mean age at index 62.0 years (SD 2.0), standardized mean difference 0.002. The age filter applies to most recent recorded age, so it also conditions on the presence of a recent record. Every 39-characteristic estimate lies within the confidence interval of its age-restricted counterpart.

**Abbreviations:** CI, confidence interval; HR, hazard ratio.

Supplementary Table 9. Secular-trend control analysis and exploratory calibrated estimates (39-characteristic model)

| Outcome | Zoster cohorts, HR (95% CI) | Tdap cohorts, HR (95% CI) | Calibrated ratio (95% CI) | P |
| --- | --- | --- | --- | --- |
| Epilepsy | 0.874 (0.778–0.982) | 0.954 (0.893–1.020) | 0.916 (0.801–1.048) | 0.20 |
| Epilepsy or seizures | 0.913 (0.838–0.994) | 0.990 (0.943–1.041) | 0.922 (0.836–1.018) | 0.11 |
| Herpes zoster | 0.811 (0.746–0.882) | 0.930 (0.885–0.978) | 0.872 (0.791–0.961) | 0.006 |
| Acute-condition composite | 1.023 (0.955–1.095) | 1.000 (0.956–1.046) | 1.023 (0.943–1.110) | 0.59 |
| All-cause mortality | 0.890 (0.845–0.937) | 1.023 (0.996–1.051) | 0.870 (0.821–0.922) | <0.001 |
| Cerebral infarction | 0.878 (0.824–0.935) | 0.967 (0.930–1.006) | 0.908 (0.843–0.978) | 0.011 |
| Dementia or delirium | 0.884 (0.828–0.944) | 0.973 (0.938–1.009) | 0.909 (0.843–0.979) | 0.012 |

Zoster cohorts: 47,746 matched pairs. Tdap cohorts: 119,754 matched pairs. The calibrated ratio divides the zoster-cohort HR by the Tdap-cohort HR; it is an exploratory adjustment that assumes the two cohort pairs share the same secular trends. P values test the calibrated ratio against 1. Skin cancer, the subject of a separate report, and the epilepsy-or-death composite are not shown. In a sensitivity analysis excluding zoster vaccination at any time (77,889 matched pairs), the Tdap positive control became null (HR, 0.987; 95% CI, 0.924–1.055). Calibrated estimates were materially unchanged: epilepsy 0.923 (95% CI, 0.802–1.062), all-cause mortality 0.881 (95% CI, 0.830–0.935), cerebral infarction 0.903 (95% CI, 0.834–0.978), and dementia or delirium 0.917 (95% CI, 0.848–0.992).

**Abbreviations:** CI, confidence interval; HR, hazard ratio.

Supplementary Table 10. Interval-specific estimates for eight outcomes in the 39-characteristic matched cohorts

| Outcome | Interval | 2018 events/at risk | 2017 events/at risk | Risk ratio (95% CI) | Hazard ratio (95% CI) | PH test P |
| --- | --- | --- | --- | --- | --- | --- |
| Epilepsy | Days 31–365 | 60/47,727 | 77/47,732 | 0.779 (0.556–1.092) | 0.780 (0.556–1.093) | 0.637 |
| | Days 366–1,260 | 171/47,667 | 214/47,655 | 0.799 (0.654–0.976) | 0.803 (0.657–0.981) | 0.740 |
| | Days 1,260–2,555 | 293/47,497 | 317/47,441 | 0.923 (0.788–1.082) | 0.943 (0.805–1.106) | 0.321 |
| Epilepsy or seizures | Days 31–365 | 115/47,713 | 133/47,715 | 0.865 (0.674–1.109) | 0.865 (0.674–1.110) | 0.142 |
| | Days 366–1,260 | 320/47,598 | 359/47,582 | 0.891 (0.767–1.035) | 0.895 (0.770–1.041) | 0.456 |
| | Days 1,260–2,555 | 551/47,279 | 602/47,223 | 0.914 (0.815–1.025) | 0.934 (0.832–1.048) | 0.990 |
| Herpes zoster (positive control) | Days 31–365 | 162/46,298 | 164/46,405 | 0.990 (0.797–1.230) | 0.991 (0.797–1.231) | 0.397 |
| | Days 366–1,260 | 334/46,136 | 486/46,241 | 0.689 (0.600–0.791) | 0.691 (0.601–0.795) | 0.452 |
| | Days 1,260–2,555 | 478/45,802 | 547/45,755 | 0.873 (0.773–0.986) | 0.892 (0.789–1.008) | 0.418 |
| Acute-condition composite (negative | Days 31–365 | 227/46,538 | 246/46,651 | 0.925 (0.773–1.107) | 0.925 (0.773–1.108) | 0.119 |

| | | | | | | |
|---|---|---|---|---|---|---|
| control) | | | | | | |
| | Days 366–1,260 | 609/46,311 | 536/46,405 | 1.139 (1.014–1.278) | 1.145 (1.019–1.286) | 0.258 |
| | Days 1,260–2,555 | 805/45,703 | 850/45,870 | 0.951 (0.864–1.046) | 0.971 (0.882–1.070) | 0.323 |
| Skin cancer, C43-C44 (second negative control)* | Days 31–365 | 369/45,553 | 373/46,025 | 1.000 (0.866–1.154) | 1.000 (0.866–1.154) | 0.064 |
| | Days 366–1,260 | 935/45,184 | 816/45,652 | 1.158 (1.055–1.271) | 1.165 (1.061–1.280) | 0.183 |
| | Days 1,260–2,555 | 1,320/44,249 | 1,328/44,837 | 1.007 (0.934–1.086) | 1.032 (0.956–1.114) | 0.257 |
| All-cause mortality (bias indicator) | Days 31–365 | 151/47,746 | 166/47,746 | 0.910 (0.730–1.134) | 0.910 (0.730–1.134) | 0.361 |
| | Days 366–1,260 | 831/47,746 | 867/47,746 | 0.958 (0.872–1.053) | 0.963 (0.876–1.060) | 0.665 |
| | Days 1,260–2,555 | 1,712/47,746 | 2,036/47,746 | 0.841 (0.790–0.896) | 0.858 (0.805–0.915) | 0.034 |
| Cerebral infarction (secondary outcome) | Days 31–365 | 202/46,734 | 253/46,633 | 0.797 (0.662–0.958) | 0.797 (0.662–0.958) | 0.656 |
| | Days 366–1,260 | 580/46,532 | 616/46,380 | 0.938 (0.838–1.050) | 0.943 (0.842–1.056) | 0.241 |
| | Days 1,260–2,555 | 986/45,953 | 1,154/45,765 | 0.851 (0.782–0.925) | 0.868 (0.798–0.945) | 0.415 |
| Dementia or delirium (secondary outcome) | Days 31–365 | 123/47,324 | 211/47,247 | 0.582 (0.466–0.727) | 0.582 (0.466–0.727) | 0.131 |
| | Days 366–1,260 | 454/47,201 | 532/47,036 | 0.850 (0.751–0.963) | 0.854 (0.754–0.968) | 0.210 |
| | Days 1,260–2,555 | 1,063/46,747 | 1,134/46,504 | 0.933 (0.859–1.013) | 0.955 (0.878–1.038) | 0.535 |

Estimates are descriptive and unadjusted for multiplicity. Days 1–30 were not covered by an interval analysis; subtracting the interval event counts from the 7-year totals implies 5 first epilepsy codes in each cohort in that period, and subtracting the at-risk denominators implies 6 and 5. The two derivations differ by one patient because adjacent intervals share the day-1,260 boundary. At-risk denominators differ between intervals because patients with the respective outcome before the start of each window were excluded. *Skin cancer (C43-C44) was executed as a second negative control in the same cohorts and is reported separately; its full-window HR was 1.066 (95% CI, 1.010–1.126) in the 39-characteristic model and 1.026 (95% CI, 0.972–1.083) in the primary 95-characteristic model.

**Abbreviations:** CI, confidence interval; PH, proportional hazards.

Supplementary Table 11. Analyses of November 2026 (TriNetX study 404683, November 14 and 15, 2026)

| Analysis | Matched pairs (largest post-match SMD) | Outcome | Window, days | 2018 events/at risk | 2017 events/at risk | Risk ratio (95% CI) | Hazard ratio (95% CI) | Log-rank P | PH test P |
|---|---|---|---|---|---|---|---|---|---|

| | | | | | | | | | |
|---|---|---|---|---|---|---|---|---|---|
| Repeated primary comparison (November 14) | 56,347 (0.027) | Epilepsy (G40) | 1–2,555 | 655/56,336 | 721/56,333 | 0.908 (0.818–1.009) | 0.924 (0.831–1.027) | 0.144 | 0.967 |
| | | Epilepsy or seizures (G40 or R56) | 1–2,555 | 1,177/56,326 | 1,267/56,325 | 0.929 (0.859–1.005) | 0.945 (0.873–1.023) | 0.161 | 0.128 |
| | | Herpes zoster (B02) | 1–2,555 | 1,123/54,887 | 1,481/54,863 | 0.758 (0.702–0.818) | 0.767 (0.710–0.829) | <0.001 | 0.115 |
| | | Acute-condition composite | 1–2,555 | 1,866/55,057 | 1,942/55,125 | 0.962 (0.904–1.024) | 0.978 (0.918–1.042) | 0.491 | 0.543 |
| | | Skin cancer (C43–C44) | 1–2,555 | 3,251/54,075 | 3,110/54,425 | 1.052 (1.003–1.104) | 1.074 (1.023–1.128) | 0.004 | 0.249 |
| | | Cerebral infarction (I63) | 1–2,555 | 2,121/55,152 | 2,401/55,135 | 0.883 (0.834–0.935) | 0.898 (0.847–0.952) | <0.001 | 0.815 |
| | | Dementia (F01–F03 or G30) | 1–2,555 | 1,645/55,876 | 1,911/55,848 | 0.860 (0.806–0.918) | 0.876 (0.821–0.936) | <0.001 | 0.129 |
| | | Delirium (F05) | 1–2,555 | 535/56,270 | 617/56,259 | 0.867 (0.773–0.973) | 0.885 (0.789–0.994) | 0.039 | 0.255 |
| | | Dementia or delirium (F01–F03 or F05) | 1–2,555 | 1,911/55,840 | 2,231/55,799 | 0.856 (0.806–0.909) | 0.871 (0.820–0.926) | <0.001 | 0.099 |
| | 56,347 (0.027) | All-cause mortality | 1–2,555 | 3,427/56,347 | 3,800/56,347 | 0.902 (0.862–0.943) | 0.920 (0.879–0.964) | <0.001 | 0.347 |
| | | Epilepsy or death | 1–2,555 | 3,932/56,213 | 4,358/56,206 | 0.902 (0.865–0.940) | 0.920 (0.881–0.960) | <0.001 | 0.279 |
| Interval analysis | 56,347 (0.027) | Epilepsy (G40) | 31–365 | 93/56,329 | 103/56,328 | 0.903 (0.682–1.195) | 0.904 (0.683–1.197) | 0.482 | 0.302 |
| | | Epilepsy or seizures (G40 or R56) | 31–365 | 142/56,313 | 171/56,308 | 0.830 (0.665–1.037) | 0.832 (0.666–1.039) | 0.104 | 0.443 |
| | | Herpes zoster (B02) | 31–365 | 166/54,868 | 206/54,816 | 0.805 (0.656–0.987) | 0.806 (0.657–0.989) | 0.039 | 0.910 |
| | | Acute-condition composite | 31–365 | 252/55,024 | 291/55,100 | 0.867 (0.733–1.026) | 0.868 (0.734–1.028) | 0.101 | 0.770 |
| | | Skin cancer (C43–C44) | 31–365 | 476/54,025 | 442/54,377 | 1.084 (0.953–1.233) | 1.086 (0.954–1.236) | 0.211 | 0.111 |
| | | Cerebral | 31–365 | 257/55,129 | 301/55,107 | 0.853 | 0.855 | 0.064 | 0.621 |

| | | | | | | | | | |
|---|---|---|---|---|---|---|---|---|---|
| | | infarction (I63) | | | | (0.723–1.008) | (0.724–1.009) | | |
| | | Dementia (F01–F03 or G30) | 31–365 | 146/55,864 | 199/55,829 | 0.733 (0.592–0.907) | 0.734 (0.593–0.909) | 0.004 | 0.035 |
| | | Delirium (F05) | 31–365 | 48/56,267 | 62/56,255 | 0.774 (0.531–1.128) | 0.776 (0.532–1.130) | 0.185 | 0.518 |
| | | Dementia or delirium (F01–F03 or F05) | 31–365 | 176/55,827 | 237/55,778 | 0.742 (0.611–0.901) | 0.743 (0.611–0.903) | 0.003 | 0.124 |
| | 56,347 (0.027) | All-cause mortality | 31–365 | 198/56,347 | 206/56,347 | 0.961 (0.791–1.168) | 0.963 (0.792–1.170) | 0.705 | 0.696 |
| Interval analysis | 56,347 (0.027) | Epilepsy (G40) | 366–1,260 | 218/56,236 | 250/56,225 | 0.872 (0.727–1.045) | 0.878 (0.732–1.053) | 0.160 | 0.502 |
| | | Epilepsy or seizures (G40 or R56) | 366–1,260 | 391/56,171 | 414/56,137 | 0.944 (0.822–1.083) | 0.950 (0.828–1.091) | 0.469 | 0.987 |
| | | Herpes zoster (B02) | 366–1,260 | 395/54,702 | 578/54,610 | 0.682 (0.601–0.775) | 0.686 (0.604–0.780) | <0.001 | 0.969 |
| | | Acute-condition composite | 366–1,260 | 640/54,772 | 633/54,809 | 1.012 (0.907–1.129) | 1.018 (0.912–1.137) | 0.745 | 0.259 |
| | | Skin cancer (C43–C44) | 366–1,260 | 1,072/53,549 | 973/53,935 | 1.110 (1.018–1.209) | 1.118 (1.025–1.220) | 0.011 | 0.089 |
| | | Cerebral infarction (I63) | 366–1,260 | 675/54,872 | 753/54,806 | 0.895 (0.808–0.993) | 0.901 (0.812–1.000) | 0.049 | 0.093 |
| | | Dementia (F01–F03 or G30) | 366–1,260 | 461/55,718 | 543/55,630 | 0.848 (0.749–0.959) | 0.854 (0.754–0.966) | 0.012 | 0.451 |
| | | Delirium (F05) | 366–1,260 | 117/56,219 | 145/56,193 | 0.807 (0.632–1.029) | 0.812 (0.637–1.036) | 0.094 | 0.377 |
| | | Dementia or delirium (F01–F03 or F05) | 366–1,260 | 525/55,651 | 621/55,541 | 0.844 (0.752–0.947) | 0.849 (0.756–0.954) | 0.006 | 0.409 |
| | 56,347 (0.027) | All-cause mortality | 366–1,260 | 1,034/56,347 | 1,077/56,347 | 0.960 (0.882–1.045) | 0.967 (0.888–1.053) | 0.442 | 0.220 |
| Interval analysis | 56,347 (0.027) | Epilepsy (G40) | 1,260–2,555 | 337/56,018 | 363/55,975 | 0.928 (0.800–1.075) | 0.955 (0.824–1.108) | 0.547 | 0.687 |
| | | Epilepsy | 1,260– | 631/55,780 | 665/55,723 | 0.948 | 0.976 | 0.658 | 0.223 |

| | | | | | | | | | |
|---|---|---|---|---|---|---|---|---|---|
| | | or seizures (G40 or R56) | 2,555 | | | (0.851–1.056) | (0.875–1.088) | | |
| | | Herpes zoster (B02) | 1,260–2,555 | 543/54,307 | 650/54,032 | 0.831 (0.742–0.931) | 0.855 (0.763–0.958) | 0.007 | 0.441 |
| | | Acute-condition composite | 1,260–2,555 | 942/54,133 | 995/54,178 | 0.948 (0.867–1.035) | 0.975 (0.892–1.065) | 0.571 | 0.508 |
| | | Skin cancer (C43–C44) | 1,260–2,555 | 1,653/52,477 | 1,648/52,963 | 1.012 (0.947–1.083) | 1.045 (0.976–1.118) | 0.210 | 0.280 |
| | | Cerebral infarction (I63) | 1,260–2,555 | 1,168/54,199 | 1,320/54,054 | 0.882 (0.816–0.954) | 0.909 (0.840–0.983) | 0.017 | 0.146 |
| | | Dementia (F01–F03 or G30) | 1,260–2,555 | 1,027/55,258 | 1,151/55,088 | 0.890 (0.818–0.967) | 0.917 (0.843–0.997) | 0.042 | 0.976 |
| | | Delirium (F05) | 1,260–2,555 | 367/56,102 | 406/56,048 | 0.903 (0.785–1.039) | 0.930 (0.808–1.071) | 0.315 | 0.621 |
| | | Dementia or delirium (F01–F03 or F05) | 1,260–2,555 | 1,198/55,127 | 1,352/54,920 | 0.883 (0.817–0.953) | 0.909 (0.841–0.983) | 0.016 | 0.932 |
| | 56,347 (0.027) | All-cause mortality | 1,260–2,555 | 2,184/56,347 | 2,509/56,347 | 0.870 (0.823–0.921) | 0.895 (0.845–0.948) | <0.001 | 0.776 |
| Tdap recipients 2018 vs 2017 | 72,102 (0.025) | Epilepsy (G40) | 1–2,555 | 1,068/72,015 | 1,160/72,001 | 0.921 (0.848–1.000) | 0.951 (0.875–1.033) | 0.236 | 0.429 |
| | | Epilepsy or seizures (G40 or R56) | 1–2,555 | 1,916/71,938 | 1,994/71,912 | 0.961 (0.903–1.022) | 0.993 (0.933–1.057) | 0.825 | 0.114 |
| | | Herpes zoster (B02) | 1–2,555 | 1,840/70,832 | 2,016/70,730 | 0.911 (0.856–0.970) | 0.940 (0.883–1.002) | 0.057 | 0.006 |
| | | Acute-condition composite | 1–2,555 | 2,161/70,785 | 2,277/70,781 | 0.949 (0.896–1.006) | 0.981 (0.925–1.040) | 0.521 | 0.012 |
| | | Skin cancer (C43–C44) | 1–2,555 | 3,522/69,618 | 3,822/69,655 | 0.922 (0.882–0.964) | 0.953 (0.910–0.997) | 0.038 | 0.039 |
| | | Cerebral infarction (I63) | 1–2,555 | 3,463/70,249 | 3,708/70,226 | 0.934 (0.892–0.977) | 0.966 (0.922–1.012) | 0.146 | <0.001 |
| | | Dementia (F01–F03 or G30) | 1–2,555 | 3,553/70,901 | 3,728/70,876 | 0.953 (0.911–0.996) | 0.990 (0.945–1.036) | 0.658 | 0.046 |
| | | Delirium (F05) | 1–2,555 | 1,085/71,887 | 1,112/71,907 | 0.976 (0.898 | 1.015 (0.934 | 0.724 | 0.031 |

| | | | | | | | | | |
|---|---|---|---|---|---|---|---|---|---|
| | | | | | | –1.060) | –1.104) | | |
| | | Dementia or delirium (F01–F03 or F05) | 1–2,555 | 3,977/70,832 | 4,149/70,805 | 0.958 (0.919–1.000) | 0.995 (0.953–1.040) | 0.835 | 0.029 |
| | 72,102 (0.025) | All-cause mortality | 1–2,555 | 7,449/72,102 | 7,669/72,102 | 0.971 (0.942–1.001) | 1.008 (0.977–1.041) | 0.603 | 0.274 |
| | | Epilepsy or death | 1–2,555 | 8,197/71,812 | 8,464/71,814 | 0.968 (0.941–0.997) | 1.004 (0.974–1.035) | 0.777 | 0.208 |
| Zoster vaccinees 2018 vs 2016 | 52,974 (0.041) | Epilepsy (G40) | 1–2,555 | 609/52,965 | 601/52,961 | 1.013 (0.906–1.133) | 1.050 (0.938–1.175) | 0.396 | 0.685 |
| | | Epilepsy or seizures (G40 or R56) | 1–2,555 | 1,097/52,959 | 1,078/52,959 | 1.018 (0.936–1.106) | 1.055 (0.970–1.147) | 0.214 | 0.295 |
| | | Herpes zoster (B02) | 1–2,555 | 1,029/51,640 | 1,362/51,492 | 0.753 (0.695–0.816) | 0.777 (0.716–0.842) | <0.001 | 0.781 |
| | | Acute-condition composite | 1–2,555 | 1,685/51,859 | 1,803/51,885 | 0.935 (0.876–0.998) | 0.965 (0.903–1.032) | 0.297 | 0.018 |
| | | Skin cancer (C43–C44) | 1–2,555 | 3,045/50,858 | 2,893/51,106 | 1.058 (1.007–1.111) | 1.098 (1.043–1.155) | <0.001 | 0.749 |
| | | Cerebral infarction (I63) | 1–2,555 | 1,958/51,919 | 2,306/51,931 | 0.849 (0.801–0.901) | 0.878 (0.826–0.932) | <0.001 | 0.765 |
| | | Dementia (F01–F03 or G30) | 1–2,555 | 1,593/52,617 | 1,942/52,553 | 0.819 (0.768–0.874) | 0.851 (0.796–0.909) | <0.001 | 0.061 |
| | | Delirium (F05) | 1–2,555 | 506/52,909 | 568/52,899 | 0.891 (0.791–1.003) | 0.929 (0.824–1.047) | 0.226 | 0.013 |
| | | Dementia or delirium (F01–F03 or F05) | 1–2,555 | 1,848/52,589 | 2,231/52,506 | 0.827 (0.779–0.879) | 0.859 (0.807–0.913) | <0.001 | 0.056 |
| | 52,974 (0.041) | All-cause mortality | 1–2,555 | 3,093/52,974 | 3,401/52,974 | 0.909 (0.868–0.953) | 0.947 (0.902–0.995) | 0.029 | 0.069 |
| | | Epilepsy or death | 1–2,555 | 3,568/52,826 | 3,863/52,863 | 0.924 (0.885–0.966) | 0.962 (0.919–1.007) | 0.096 | 0.095 |
| Established care (visit 365–730 days before index) | 34,055 (0.024) | Epilepsy (G40) | 1–2,555 | 410/34,054 | 462/34,049 | 0.887 (0.777–1.013) | 0.897 (0.785–1.025) | 0.109 | 0.849 |
| | | Epilepsy or | 1–2,555 | 749/34,051 | 798/34,045 | 0.938 (0.850 | 0.949 (0.858 | 0.299 | 0.461 |

| | | | | | | | | | |
|---|---|---|---|---|---|---|---|---|---|
| | | seizures (G40 or R56) | | | | –1.036) | –1.048) | | |
| | | Herpes zoster (B02) | 1–2,555 | 797/32,700 | 1,049/32,721 | 0.760 (0.694–0.833) | 0.765 (0.698–0.839) | <0.001 | 0.504 |
| | | Acute-condition composite | 1–2,555 | 1,319/32,909 | 1,335/32,972 | 0.990 (0.919–1.067) | 1.001 (0.927–1.080) | 0.983 | 0.889 |
| | | Skin cancer (C43–C44) | 1–2,555 | 2,070/32,154 | 1,984/32,405 | 1.051 (0.991–1.116) | 1.067 (1.003–1.135) | 0.039 | 0.355 |
| | | Cerebral infarction (I63) | 1–2,555 | 1,387/33,051 | 1,509/33,077 | 0.920 (0.857–0.988) | 0.930 (0.865–1.000) | 0.051 | 0.157 |
| | | Dementia (F01–F03 or G30) | 1–2,555 | 1,094/33,708 | 1,235/33,664 | 0.885 (0.817–0.958) | 0.894 (0.824–0.970) | 0.007 | 0.003 |
| | | Delirium (F05) | 1–2,555 | 393/33,991 | 414/33,981 | 0.949 (0.827–1.089) | 0.962 (0.838–1.104) | 0.581 | 0.141 |
| | | Dementia or delirium (F01–F03 or F05) | 1–2,555 | 1,299/33,674 | 1,451/33,614 | 0.894 (0.830–0.962) | 0.903 (0.838–0.973) | 0.008 | 0.006 |
| | 34,055 (0.024) | All-cause mortality | 1–2,555 | 2,317/34,055 | 2,554/34,055 | 0.907 (0.859–0.958) | 0.917 (0.867–0.970) | 0.003 | 0.451 |
| | | Epilepsy or death | 1–2,555 | 2,623/33,950 | 2,902/33,963 | 0.904 (0.860–0.951) | 0.914 (0.867–0.963) | 0.001 | 0.358 |
| Age 60–75 years at index | 51,586 (0.024) | Epilepsy (G40) | 1–2,555 | 552/51,576 | 650/51,570 | 0.849 (0.759–0.951) | 0.865 (0.772–0.968) | 0.012 | 0.802 |
| | | Epilepsy or seizures (G40 or R56) | 1–2,555 | 995/51,567 | 1,123/51,562 | 0.886 (0.814–0.964) | 0.902 (0.828–0.982) | 0.018 | 0.356 |
| | | Herpes zoster (B02) | 1–2,555 | 1,019/50,223 | 1,336/50,284 | 0.764 (0.705–0.828) | 0.774 (0.713–0.840) | <0.001 | 0.077 |
| | | Acute-condition composite | 1–2,555 | 1,660/50,392 | 1,798/50,480 | 0.925 (0.866–0.988) | 0.940 (0.880–1.005) | 0.071 | 0.635 |
| | | Skin cancer (C43–C44) | 1–2,555 | 2,876/49,676 | 2,813/49,917 | 1.027 (0.977–1.081) | 1.050 (0.997–1.106) | 0.067 | 0.266 |
| | | Cerebral infarction (I63) | 1–2,555 | 1,754/50,580 | 2,033/50,550 | 0.862 (0.810–0.918) | 0.877 (0.823–0.935) | <0.001 | 0.555 |
| | | Dementia (F01–F03 or | 1–2,555 | 1,225/51,324 | 1,340/51,278 | 0.913 (0.846– | 0.933 (0.863– | 0.080 | 0.023 |

| | | | | | | | | | |
|---|---|---|---|---|---|---|---|---|---|
| | | G30) | | | | 0.986) | 1.008) | | |
| | | Delirium (F05) | 1–2,555 | 401/51,533 | 484/51,515 | 0.828 (0.726–0.945) | 0.847 (0.742–0.967) | 0.014 | 0.008 |
| | | Dementia or delirium (F01–F03 or F05) | 1–2,555 | 1,466/51,300 | 1,615/51,233 | 0.907 (0.846–0.972) | 0.926 (0.862–0.993) | 0.032 | 0.016 |
| | 51,586 (0.024) | All-cause mortality | 1–2,555 | 2,656/51,586 | 2,963/51,586 | 0.896 (0.852–0.943) | 0.916 (0.869–0.965) | 0.001 | 0.118 |
| | | Epilepsy or death | 1–2,555 | 3,085/51,453 | 3,474/51,460 | 0.888 (0.847–0.931) | 0.906 (0.863–0.951) | <0.001 | 0.104 |
| Zoster vaccinees 2017 vs 2016, both live vaccine | 51,138 (0.020) | Epilepsy (G40) | 1–2,555 | 620/51,125 | 577/51,126 | 1.075 (0.960–1.203) | 1.089 (0.973–1.220) | 0.139 | 0.665 |
| | | Epilepsy or seizures (G40 or R56) | 1–2,555 | 1,112/51,117 | 1,025/51,124 | 1.085 (0.998–1.180) | 1.100 (1.011–1.198) | 0.027 | 0.777 |
| | | Herpes zoster (B02) | 1–2,555 | 1,302/49,799 | 1,297/49,688 | 1.002 (0.928–1.081) | 1.015 (0.940–1.096) | 0.709 | 0.038 |
| | | Acute-condition composite | 1–2,555 | 1,737/50,048 | 1,758/50,032 | 0.988 (0.925–1.054) | 1.000 (0.936–1.068) | 0.997 | 0.267 |
| | | Skin cancer (C43–C44) | 1–2,555 | 2,765/49,416 | 2,721/49,347 | 1.015 (0.964–1.068) | 1.028 (0.975–1.084) | 0.301 | 0.130 |
| | | Cerebral infarction (I63) | 1–2,555 | 2,145/50,073 | 2,164/50,076 | 0.991 (0.935–1.051) | 1.004 (0.946–1.066) | 0.893 | 0.414 |
| | | Dementia (F01–F03 or G30) | 1–2,555 | 1,725/50,713 | 1,723/50,732 | 1.002 (0.938–1.069) | 1.017 (0.951–1.087) | 0.621 | 0.521 |
| | | Delirium (F05) | 1–2,555 | 555/51,062 | 523/51,071 | 1.061 (0.942–1.195) | 1.079 (0.957–1.216) | 0.213 | 0.699 |
| | | Dementia or delirium (F01–F03 or F05) | 1–2,555 | 2,023/50,660 | 1,992/50,690 | 1.016 (0.956–1.080) | 1.032 (0.970–1.098) | 0.316 | 0.414 |
| | 51,138 (0.020) | All-cause mortality | 1–2,555 | 3,322/51,138 | 3,136/51,138 | 1.059 (1.010–1.111) | 1.077 (1.026–1.131) | 0.003 | 0.849 |
| | | Epilepsy or death | 1–2,555 | 3,799/51,001 | 3,579/51,039 | 1.062 (1.017–1.110) | 1.080 (1.032–1.131) | 0.001 | 0.971 |
| No cerebrovascul | 54,376 (0.030) | Epilepsy (G40) | 1–2,555 | 571/54,367 | 610/54,363 | 0.936 (0.836 | 0.953 (0.850 | 0.409 | 0.947 |

| | | | | | | | | | |
|---|---|---|---|---|---|---|---|---|---|
| ar disease or dementia before index | | | | | | –1.049) | –1.068) | | |
| | | Epilepsy or seizures (G40 or R56) | 1–2,555 | 1,019/54,358 | 1,111/54,356 | 0.917 (0.843–0.998) | 0.933 (0.857–1.016) | 0.112 | 0.356 |
| | | Herpes zoster (B02) | 1–2,555 | 1,031/52,962 | 1,420/52,986 | 0.726 (0.671–0.786) | 0.735 (0.679–0.797) | <0.001 | 0.061 |
| | | Acute-condition composite | 1–2,555 | 1,766/53,178 | 1,878/53,274 | 0.942 (0.884–1.004) | 0.957 (0.897–1.022) | 0.190 | 0.118 |
| | | Skin cancer (C43–C44) | 1–2,555 | 3,084/52,266 | 3,029/52,553 | 1.024 (0.975–1.075) | 1.045 (0.994–1.099) | 0.086 | 0.167 |
| | | Cerebral infarction (I63) | 1–2,555 | 2,015/54,359 | 2,308/54,358 | 0.873 (0.823–0.926) | 0.887 (0.836–0.942) | <0.001 | 0.682 |
| | | Dementia (F01–F03 or G30) | 1–2,555 | 1,494/54,361 | 1,768/54,344 | 0.845 (0.789–0.904) | 0.861 (0.804–0.922) | <0.001 | 0.001 |
| | | Delirium (F05) | 1–2,555 | 418/54,335 | 518/54,319 | 0.807 (0.710–0.917) | 0.825 (0.725–0.939) | 0.003 | 0.007 |
| | | Dementia or delirium (F01–F03 or F05) | 1–2,555 | 1,713/54,323 | 2,046/54,289 | 0.837 (0.786–0.891) | 0.852 (0.799–0.909) | <0.001 | <0.001 |
| | 54,376 (0.030) | All-cause mortality | 1–2,555 | 2,931/54,376 | 3,393/54,376 | 0.864 (0.823–0.906) | 0.882 (0.839–0.927) | <0.001 | 0.202 |
| | | Epilepsy or death | 1–2,555 | 3,366/54,236 | 3,879/54,238 | 0.868 (0.830–0.907) | 0.885 (0.845–0.927) | <0.001 | 0.137 |
| 83 covariates of the cardiovascular analysis | 57,552 (0.010) | Epilepsy (G40) | 1–2,555 | 675/57,542 | 738/57,536 | 0.915 (0.824–1.015) | 0.929 (0.837–1.031) | 0.164 | 0.952 |
| | | Epilepsy or seizures (G40 or R56) | 1–2,555 | 1,214/57,532 | 1,299/57,528 | 0.935 (0.865–1.010) | 0.949 (0.878–1.026) | 0.190 | 0.076 |
| | | Herpes zoster (B02) | 1–2,555 | 1,077/55,961 | 1,513/56,012 | 0.712 (0.660–0.770) | 0.720 (0.666–0.778) | <0.001 | 0.244 |
| | | Acute-condition composite | 1–2,555 | 1,918/56,264 | 1,997/56,279 | 0.961 (0.903–1.022) | 0.975 (0.915–1.038) | 0.421 | 0.548 |
| | | Skin cancer (C43–C44) | 1–2,555 | 3,193/55,572 | 3,148/55,582 | 1.014 (0.967–1.064) | 1.032 (0.983–1.085) | 0.203 | 0.319 |
| | | Cerebral infarction | 1–2,555 | 2,149/56,299 | 2,441/56,310 | 0.881 (0.832 | 0.894 (0.843 | <0.001 | 0.702 |

| | | | | | | | | | |
|---|---|---|---|---|---|---|---|---|---|
| | | (I63) | | | | –0.932) | –0.947) | | |
| | | Dementia (F01–F03 or G30) | 1–2,555 | 1,715/57,166 | 1,924/57,041 | 0.889 (0.834–0.948) | 0.905 (0.848–0.966) | 0.003 | 0.035 |
| | | Delirium (F05) | 1–2,555 | 525/57,481 | 626/57,461 | 0.838 (0.747–0.941) | 0.854 (0.761–0.960) | 0.008 | 0.013 |
| | | Dementia or delirium (F01–F03 or F05) | 1–2,555 | 1,984/57,132 | 2,249/56,991 | 0.880 (0.829–0.934) | 0.895 (0.842–0.951) | <0.001 | 0.015 |
| | 57,548 (0.010) | All-cause mortality | 1–2,555 | 3,562/57,548 | 3,852/57,548 | 0.925 (0.885–0.966) | 0.943 (0.901–0.987) | 0.012 | 0.096 |
| | | Epilepsy or death | 1–2,555 | 4,076/57,393 | 4,421/57,401 | 0.922 (0.885–0.961) | 0.940 (0.900–0.980) | 0.004 | 0.107 |
| Repeated primary comparison (November 15, same-day reference) | 54,405 (0.022) | Epilepsy (G40) | 1–2,555 | 617/54,397 | 710/54,389 | 0.869 (0.781–0.967) | 0.884 (0.793–0.984) | 0.025 | 0.895 |
| | | Epilepsy or seizures (G40 or R56) | 1–2,555 | 1,096/54,387 | 1,223/54,381 | 0.896 (0.827–0.971) | 0.911 (0.840–0.989) | 0.025 | 0.663 |
| | | Herpes zoster (B02) | 1–2,555 | 1,091/52,950 | 1,449/52,937 | 0.753 (0.697–0.814) | 0.763 (0.705–0.825) | <0.001 | 0.089 |
| | | Acute-condition composite | 1–2,555 | 1,853/53,175 | 1,868/53,203 | 0.992 (0.932–1.057) | 1.010 (0.947–1.077) | 0.764 | 0.470 |
| | | Skin cancer (C43–C44) | 1–2,555 | 3,099/52,237 | 3,011/52,532 | 1.035 (0.986–1.087) | 1.057 (1.005–1.111) | 0.030 | 0.322 |
| | | Cerebral infarction (I63) | 1–2,555 | 2,010/53,205 | 2,336/53,202 | 0.860 (0.812–0.912) | 0.874 (0.824–0.928) | <0.001 | 0.865 |
| | | Dementia (F01–F03 or G30) | 1–2,555 | 1,626/53,965 | 1,876/53,912 | 0.866 (0.811–0.924) | 0.883 (0.826–0.943) | <0.001 | 0.002 |
| | | Delirium (F05) | 1–2,555 | 519/54,343 | 589/54,320 | 0.881 (0.783–0.990) | 0.900 (0.800–1.013) | 0.081 | 0.104 |
| | | Dementia or delirium (F01–F03 or F05) | 1–2,555 | 1,865/53,938 | 2,176/53,865 | 0.856 (0.806–0.909) | 0.872 (0.820–0.928) | <0.001 | 0.004 |
| | 54,405 (0.022) | All-cause mortality | 1–2,555 | 3,225/54,405 | 3,640/54,405 | 0.886 (0.846–0.928) | 0.905 (0.863–0.949) | <0.001 | 0.061 |

| | | | | | | | | | |
|---|---|---|---|---|---|---|---|---|---|
| | | Epilepsy or death | 1–2,555 | 3,696/54,280 | 4,191/54,276 | 0.882 (0.845–0.920) | 0.899 (0.860–0.940) | <0.001 | 0.037 |
| Product-confirmed cohorts (CPT or RxNorm ingredient) | 51,347 (0.023) | Epilepsy (G40) | 1–2,555 | 592/51,333 | 665/51,334 | 0.890 (0.797–0.994) | 0.906 (0.811–1.012) | 0.080 | 0.892 |
| | | Epilepsy or seizures (G40 or R56) | 1–2,555 | 1,073/51,322 | 1,156/51,327 | 0.928 (0.855–1.008) | 0.944 (0.869–1.026) | 0.177 | 0.127 |
| | | Herpes zoster (B02) | 1–2,555 | 1,032/49,914 | 1,401/49,929 | 0.737 (0.681–0.798) | 0.746 (0.688–0.808) | <0.001 | 0.393 |
| | | Acute-condition composite | 1–2,555 | 1,704/50,146 | 1,796/50,196 | 0.950 (0.890–1.014) | 0.965 (0.903–1.031) | 0.291 | 0.399 |
| | | Skin cancer (C43–C44) | 1–2,555 | 2,995/49,218 | 2,857/49,539 | 1.055 (1.004–1.109) | 1.078 (1.024–1.135) | 0.004 | 0.233 |
| | | Cerebral infarction (I63) | 1–2,555 | 1,928/50,251 | 2,235/50,212 | 0.862 (0.812–0.915) | 0.876 (0.824–0.931) | <0.001 | 0.849 |
| | | Dementia (F01–F03 or G30) | 1–2,555 | 1,497/50,928 | 1,810/50,873 | 0.826 (0.772–0.884) | 0.841 (0.786–0.901) | <0.001 | 0.027 |
| | | Delirium (F05) | 1–2,555 | 480/51,290 | 568/51,264 | 0.845 (0.748–0.953) | 0.863 (0.764–0.974) | 0.017 | 0.392 |
| | | Dementia or delirium (F01–F03 or F05) | 1–2,555 | 1,754/50,913 | 2,094/50,826 | 0.836 (0.786–0.890) | 0.851 (0.799–0.907) | <0.001 | 0.043 |
| | 51,347 (0.023) | All-cause mortality | 1–2,555 | 3,071/51,347 | 3,522/51,347 | 0.872 (0.832–0.914) | 0.889 (0.847–0.934) | <0.001 | 0.018 |
| | | Epilepsy or death | 1–2,555 | 3,528/51,203 | 4,041/51,228 | 0.873 (0.836–0.912) | 0.890 (0.851–0.931) | <0.001 | 0.016 |
| Calibrated ratio, zoster 2018 vs 2017 / Tdap 2018 vs 2017 (exploratory) | 56,347 / 72,102 | Epilepsy (G40) | 1–2,555 | — | — | — | 0.972 (0.849–1.112) | — | — |
| | | Epilepsy or seizures (G40 or R56) | 1–2,555 | — | — | — | 0.952 (0.860–1.053) | — | — |
| | | Herpes zoster (B02) | 1–2,555 | — | — | — | 0.816 (0.738–0.902) | — | — |
| | | Acute-condition | 1–2,555 | — | — | — | 0.997 (0.915 | — | — |

| | | | | | | | | | |
|---|---|---|---|---|---|---|---|---|---|
| | | composite | | | | | –1.087) | | |
| | | Skin cancer (C43–C44) | 1–2,555 | — | — | — | 1.127 (1.054–1.205) | — | — |
| | | Cerebral infarction (I63) | 1–2,555 | — | — | — | 0.930 (0.863–1.002) | — | — |
| | | Dementia (F01–F03 or G30) | 1–2,555 | — | — | — | 0.885 (0.817–0.959) | — | — |
| | | Delirium (F05) | 1–2,555 | — | — | — | 0.872 (0.756–1.006) | — | — |
| | | Dementia or delirium (F01–F03 or F05) | 1–2,555 | — | — | — | 0.875 (0.812–0.943) | — | — |
| | | All-cause mortality | 1–2,555 | — | — | — | 0.913 (0.863–0.965) | — | — |
| | | Epilepsy or death | 1–2,555 | — | — | — | 0.916 (0.869–0.966) | — | — |

All analyses compare zoster vaccinees of April to September 2018 with those of April to September 2017 unless stated otherwise. Cohorts were matched 1:1 on 90 characteristics (83-covariate model: the covariates of the cardiovascular analysis, main-text ref. 15). Each analysis was run twice on the same cohorts, with nine diagnosis outcomes and with the two death outcomes; matched pairs are given for each run. The analyses of November 14 used the data refresh of 11:54 am that day (78 HCOs online); those of November 15 the refresh of 11:44 pm on November 14 (78 HCOs online; 77 for the same-day reference and the product-confirmed cohorts). Prior-outcome exclusion applied to all outcomes except all-cause mortality. The calibrated ratio divides the zoster-cohort HR by the Tdap-cohort HR, with the standard error of the log ratio taken as the root sum of squares of the component standard errors. Only complete runs are shown. Estimates are descriptive and unadjusted for multiplicity.

**Abbreviations:** CI, confidence interval; HCO, healthcare organization; PH, proportional hazards; SMD, standardized mean difference; Tdap, tetanus, diphtheria and pertussis vaccine.

Supplementary Table 12. Zoster-vaccine records before index in the base cohorts (characteristics check, November 2026)

| Term | Description | 2018 cohort (n=143,784) | 2017 cohort (n=59,112) |
|---|---|---|---|
| CPT 90750 | Zoster vaccine, recombinant, adjuvanted | 66 | 0 |
| CPT 90736 | Zoster vaccine, live | 13 | 0 |
| ATC J07BK | Varicella zoster vaccines | 87 | 48 |
| CVX 188 | Zoster vaccine, unspecified formulation (parent of the two RxNorm terms) | 486 | 50 |

| | | | |
|---|---|---|---|
| RxNorm 1292422 | Varicella-zoster virus vaccine live (Oka-Merck) strain | 87 | 48 |
| RxNorm 1986821 | Varicella zoster virus glycoprotein E | 472 | 10 |

Characteristics were run on November 15, 2026, on the base cohorts of the primary comparison in study 404683 (MS_RZVEPI_V39_BASE_F1) and in the primary analysis of study 394890, which returned identical counts; they were returned for 143,784 of 144,462 patients in the 2018 cohort and all 59,112 in the 2017 cohort. The characteristics window ran from any time to 1 day before index, the window of the all-history exclusion, which lists CPT 90750, CPT 90736, ATC J07BK, CVX 188 and RxNorm 1292422 and includes RxNorm 1986821 through its parent term CVX 188. Counts are patients with at least one record of the term; the terms overlap because the two RxNorm ingredients are children of CVX 188. The counts reflect the network data of November 2026, not those of the primary analysis of September 2026.

**Abbreviations:** ATC, Anatomical Therapeutic Chemical classification; CPT, Current Procedural Terminology; CVX, vaccine administered code set.

### Supplementary Figures

Supplementary Fig. 1. All analyses of October 2026

Hazard ratios (HRs) with 95% confidence intervals (CIs) from the analyses run on October 6 and 7, 2026, in TriNetX study 404683. Cohorts were matched on the 90 of 95 characteristics that rendered (one-year diagnostic-intensity model: 93 characteristics). a, Newly recorded epilepsy under alternative specifications: the re-executed primary comparison, follow-up intervals, outcome definitions, cohort variants and calendar controls. b, Diagnostic, cognitive and mortality outcomes used as bias diagnostics; cerebral infarction was analysed in the cohorts without the product-specific procedure code. The platform re-matched the cohorts at each outcome run, so the number of matched pairs differs between rows. Filled markers indicate that the 95% CI excludes 1; open markers that it includes 1. Estimates below 1 favour the 2018 cohort. Suppressed and non-returned results (days 1–30; days 1,260–2,555) are not shown. Values are given in Supplementary Table 6; selected estimates appear in Fig. 2b of the main text.

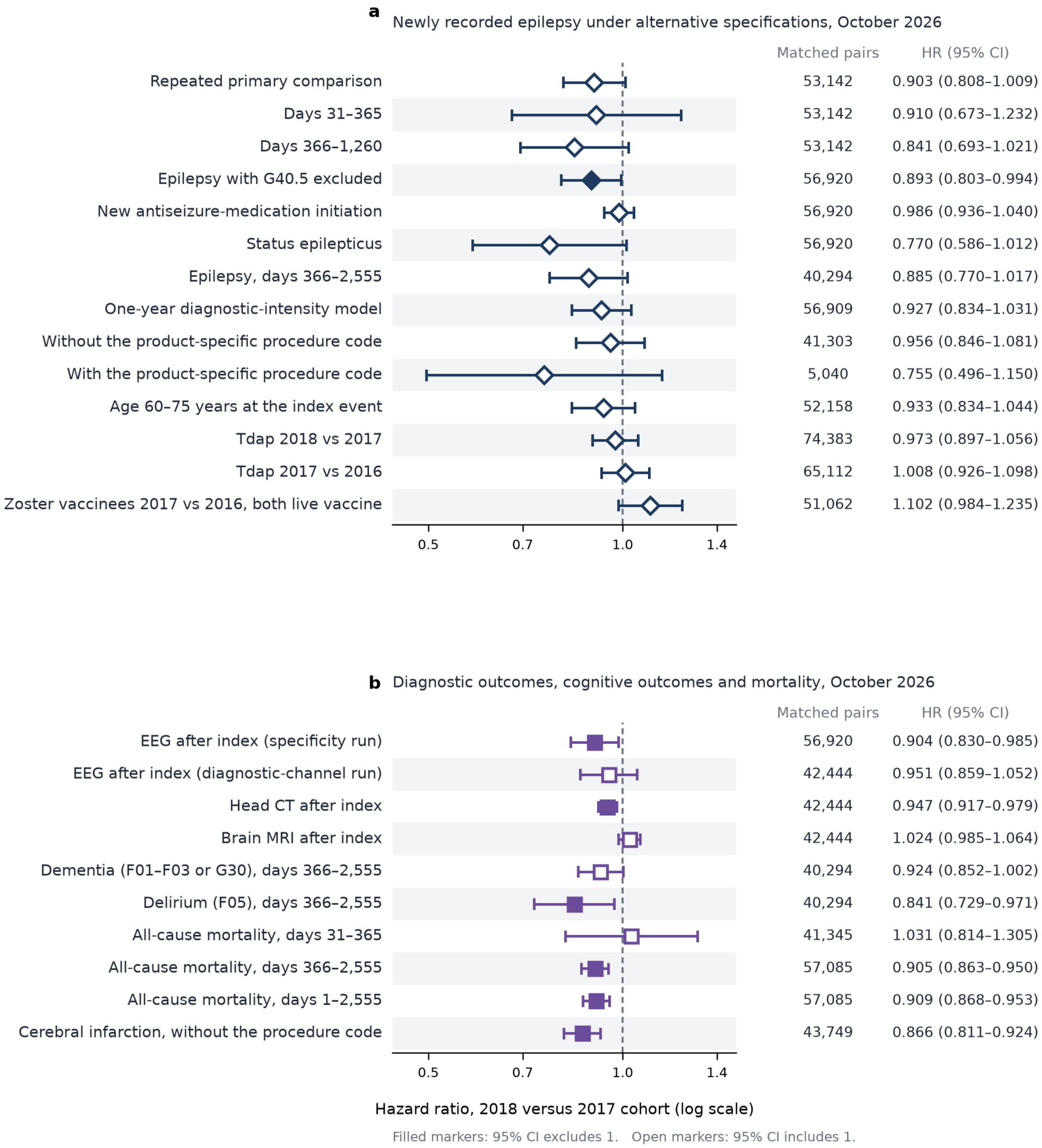


Supplementary Fig. 2. Interval-specific hazard ratios for eight outcomes

Hazard ratios (HRs) for eight outcomes in three consecutive follow-up intervals in the 39-characteristic matched cohorts (full-window estimates are given in Supplementary Table 4). Interval estimates on later network data are given in Supplementary Tables 6 (October 2026) and 11 (November 2026). Skin cancer is the second negative control; the epilepsy-or-death composite is not shown by interval. Filled markers indicate that the 95% confidence interval (CI) excludes 1; open markers that it includes 1. Estimates below 1 favour the 2018 cohort. All-cause mortality is the bias indicator; cerebral infarction and dementia or delirium are secondary outcomes that predispose to epilepsy. Estimates are descriptive and unadjusted for multiplicity; days 1–30 were not analysed as a separate interval, within-interval event counts are small, and adjacent intervals share the day-1,260 boundary because the platform's window limits are inclusive.

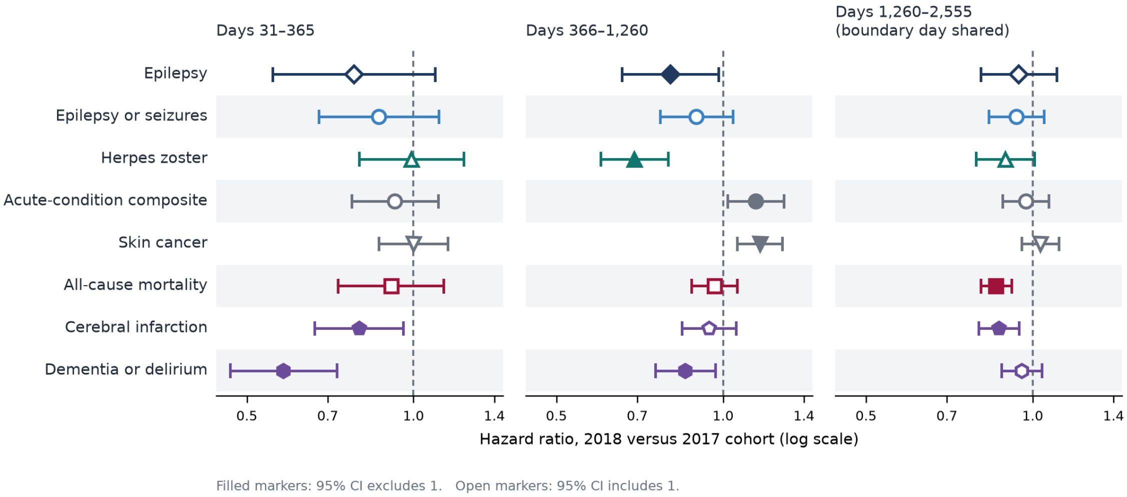
