## Supplementary material for "Recombinant zoster vaccine and the risk of epilepsy in older adults": RECORD checklist

Checklist items reproduced from Benchimol EI, Smeeth L, Guttmann A, et al. The REporting of studies Conducted using Observational Routinely-collected health Data (RECORD) Statement. PLoS Med. 2015;12:e1001885 (CC BY 4.0). Locations refer to section headings of the manuscript, its tables and figures, and the Supplementary Information.

| Section/topic | Item | STROBE item | Location in manuscript | RECORD item | Location in manuscript |
| --- | --- | --- | --- | --- | --- |
| Title and abstract | 1 | (a) Indicate the study's design with a commonly used term in the title or the abstract. (b) Provide in the abstract an informative and balanced summary of what was done and what was found. | (a) Abstract (natural experiment; matched adults vaccinated with the recombinant vaccine in its first season and with the live vaccine a year earlier); propensity score matching on 95 characteristics in Methods. (b) Abstract: the primary estimate (12% lower hazard), the direction of the sensitivity analyses and the comparison of two live-vaccine seasons are reported before the conclusion. | RECORD 1.1: The type of data used should be specified in the title or abstract. When possible, the name of the databases used should be included.<br>RECORD 1.2: If applicable, the geographic region and time frame within which the study took place should be reported in the title or abstract.<br>RECORD 1.3: If linkage between databases was conducted for the study, this should be clearly stated in the title or abstract. | 1.1: Abstract ('Using US electronic health records'); the network, the TriNetX US Collaborative Network, is named in Methods, Study design and data source. 1.2: Abstract (United States; first recombinant-vaccine season and the preceding season; seven-year follow-up); exact index windows in Methods. 1.3: Not applicable; no linkage. |
| Introduction: background rationale | 2 | Explain the scientific background and rationale for the investigation being reported. | Introduction, paragraphs 1 to 3. | | |
| Introduction: objectives | 3 | State specific objectives, including any prespecified hypotheses. | Introduction, paragraph 4 (hypothesis, comparison, secondary outcomes and the analyses used to test alternative explanations). No analysis plan was registered (Methods, Analysis hierarchy; Discussion, paragraph 9). | | |
| Methods: study design | 4 | Present key elements of study design early in the paper. | Methods, Study design and data source (retrospective, propensity score-matched cohort study); Introduction, paragraphs 3 and 4, and Discussion, paragraph 1 (calendar-era natural experiment); Abstract. | | |
| Methods: setting | 5 | Describe the setting, locations, and relevant dates, including periods of recruitment, exposure, follow-up, and data collection. | Methods, Study design and data source (TriNetX US Collaborative Network; execution dates and HCO counts of each analysis set); Methods, Study design and data source, second paragraph (index windows April 1–September 30, 2017 and 2018); Methods, Outcomes (day 1 through day 2,555); Supplementary Table 1. | | |
| Methods: participants | 6 | (a) Cohort study: Give the eligibility criteria and the sources and methods of selection of participants. Describe methods of follow-up. (b) Cohort study: | (a) Methods, Cohort definitions and exposure proxy; Methods, Statistical analysis (censoring after the last record). (b) Methods, Propensity | RECORD 6.1: The methods of study population selection (such as codes or algorithms used to identify subjects) should be listed in detail. If this is not | 6.1: Methods, Cohort definitions and exposure proxy; Supplementary Table 1. 6.2: Exposure codes were not validated against administration |

| | | | | | |
|---|---|---|---|---|---|
| | | For matched studies, give matching criteria and number of exposed and unexposed. | score matching and Analysis hierarchy; Results, Study population; Fig. 1c. | possible, an explanation should be provided. RECORD 6.2: Any validation studies of the codes or algorithms used to select the population should be referenced. If validation was conducted for this study and not published elsewhere, detailed methods and results should be provided. RECORD 6.3: If the study involved linkage of databases, consider use of a flow diagram or other graphical display to demonstrate the data linkage process, including the number of individuals with linked data at each stage. | records (Results, Study population, share of patients with a record naming the product; Supplementary Table 1, exposure interpretation); the accuracy of epilepsy codes in validation studies and validated case definitions are cited (refs 31–33) with the reason they could not be applied (Methods, Outcomes; Discussion, paragraph 8). 6.3: Not applicable; no linkage. |
| Methods: variables | 7 | Clearly define all outcomes, exposures, predictors, potential confounders, and effect modifiers. Give diagnostic criteria, if applicable. | Methods, Cohort definitions and exposure proxy; Propensity score matching; Outcomes. | RECORD 7.1: A complete list of codes and algorithms used to classify exposures, outcomes, confounders, and effect modifiers should be provided. If these cannot be reported, an explanation should be provided. | Methods (exposure and outcome codes; matching characteristics by domain); Supplementary Table 1 (every implemented code, including the 39 preventive-care codes and the 14 RxNorm ingredients of antiseizure-medication initiation); Supplementary Table 2 and Supplementary Data 1 (platform code of every displayed characteristic). |
| Methods: data sources/measurement | 8 | For each variable of interest, give sources of data and details of methods of assessment (measurement). Describe comparability of assessment methods if there is more than one group. | Methods, Study design and data source; Propensity score matching (all record history up to 1 day before index); Outcomes. Both cohorts were drawn from the same network with identical definitions. | | |
| Methods: bias | 9 | Describe any efforts to address potential sources of bias. | Methods, Propensity score matching and Analysis hierarchy; Methods, Outcomes (positive and negative controls, bias indicator, negative-control panels); Methods, Control and sensitivity analyses (Tdap secular-trend control, comparisons between seasons without a change of vaccine, frailty and preventive-care blocks, the 83 covariates of the cardiovascular analysis, age restriction, exposure-coding, product-confirmed and diagnostic-intensity variants, established care, no cerebrovascular disease or dementia before index); Results, Sensitivity analyses and Calendar and temporal analyses. | | |
| Methods: study size | 10 | Explain how the study size was arrived at. | All eligible patients in the network were included (Results, Study population; Fig. 1c). No sample-size calculation was performed. | | |

| | | | | | |
|---|---|---|---|---|---|
| Methods: quantitative variables | 11 | Explain how quantitative variables were handled in the analyses. If applicable, describe which groupings were chosen and why. | Age at index entered the propensity model as a continuous variable (Methods, Propensity score matching; Supplementary Table 1); the age-restricted analyses used 60–75 years (Methods, Control and sensitivity analyses). | | |
| Methods: statistical methods | 12 | (a) Describe all statistical methods, including those used to control for confounding. (b) Describe any methods used to examine subgroups and interactions. (c) Explain how missing data were addressed. (d) Cohort study: If applicable, explain how loss to follow-up was addressed. (e) Describe any sensitivity analyses. | (a) Methods, Propensity score matching; Statistical analysis. (b) Methods, Control and sensitivity analyses (age-restricted analyses); Methods, Statistical analysis (interval analyses). (c) Methods, Statistical analysis (a characteristic or outcome counted as present only when a code was recorded; missing values could not be imputed). (d) Methods, Statistical analysis (censoring after the last record). (e) Methods, Analysis hierarchy and Control and sensitivity analyses; Supplementary Tables 3, 6, 7, 11 and 12. | RECORD 12.1: Authors should describe the extent to which the investigators had access to the database population used to create the study population. RECORD 12.2: Authors should provide information on the data cleaning methods used in the study. | 12.1: Methods, Study design and data source and Statistical analysis (aggregate analyses within the platform); Data availability. 12.2: Methods, Study design and data source (data harmonized by the platform; no study-specific data cleaning possible on aggregate output). |
| Methods: linkage | | | | RECORD 12.3: State whether the study included person-level, institutional-level, or other data linkage across two or more databases. The methods of linkage and methods of linkage quality evaluation should be provided. | Not applicable; the federated network was queried directly and no linkage was performed. |
| Results: participants | 13 | (a) Report the numbers of individuals at each stage of the study (e.g., numbers potentially eligible, examined for eligibility, confirmed eligible, included in the study, completing follow-up, and analysed). (b) Give reasons for nonparticipation at each stage. (c) Consider use of a flow diagram. | (a) Results, Study population; Fig. 1c; Supplementary Table 1 (cohort sizes of every executed run); Supplementary Table 7. (b) The unmatched 2018 patients are characterized in the Supplementary Results (implied mean age 71.4 years); the platform does not report reasons for non-matching. (c) Fig. 1c. | RECORD 13.1: Describe in detail the selection of the persons included in the study (i.e., study population selection), including filtering based on data quality, data availability, and linkage. The selection of included persons can be described in the text and/or by means of the study flow diagram. | Results, Study population; Methods, Cohort definitions and exposure proxy; Fig. 1c; Supplementary Table 1. |
| Results: descriptive data | 14 | (a) Give characteristics of study participants (e.g., demographic, clinical, and social) and information on exposures and potential confounders. (b) Indicate the number of participants with missing data for each variable of interest. (c) Cohort study: summarise follow-up time (e.g., average and total amount). | (a) Table 1; Supplementary Table 2; Supplementary Data 1. (b) Unknown race and unknown ethnicity are shown as categories (Supplementary Table 2); other variables are coded present or absent (Methods, Statistical analysis). (c) Results, Study population (mean and median follow-up); Supplementary Results. | | |
| Results: outcome data | 15 | Cohort study: Report numbers of outcome events or summary measures over time. | Table 2; Fig. 2a; Results, Newly recorded epilepsy; Supplementary Table 10 and Supplementary Fig. 2 (by interval); Supplementary Table 6. | | |
| Results: main results | 16 | (a) Give unadjusted estimates and, if | (a) Results, Newly recorded epilepsy; | | |

| | | | | | |
|---|---|---|---|---|---|
| | | applicable, confounder-adjusted estimates and their precision (e.g., 95% confidence interval). Make clear which confounders were adjusted for and why they were included. (b) Report category boundaries when continuous variables were categorized. (c) If relevant, consider translating estimates of relative risk into absolute risk for a meaningful time period. | Table 2; Supplementary Table 4 (estimates across the four propensity models); matching characteristics in Methods, Propensity score matching, and Supplementary Table 1. (b) Age 60–75 years (Methods, Control and sensitivity analyses). (c) Results, Newly recorded epilepsy (absolute risk difference −0.17 percentage points over 7 years); Table 2 (event counts and at-risk denominators). | | |
| Results: other analyses | 17 | Report other analyses done—e.g., analyses of subgroups and interactions and sensitivity analyses | Results, Sensitivity analyses; Results, Calendar and temporal analyses; Fig. 2b; Fig. 3; Supplementary Tables 3–6 and 8–12; Supplementary Figs 1 and 2; Supplementary Results. | | |
| Discussion: key results | 18 | Summarise key results with reference to study objectives. | Discussion, paragraph 1. | | |
| Discussion: limitations | 19 | Discuss limitations of the study, taking into account sources of potential bias or imprecision. Discuss both direction and magnitude of any potential bias. | Discussion, paragraph 4 (findings that are ambiguous or point the other way: comparisons between seasons, Tdap calibration, early selection), paragraph 5 (mortality as an imperfect bias indicator), paragraph 8 (residual confounding, healthy-vaccinee bias and E value; first recorded epilepsy code and code validity; incomplete exposure contrast and comparator crossover) and paragraph 9 (matching retention; competing risk of death and mediation; no registered plan; multiplicity). | RECORD 19.1: Discuss the implications of using data that were not created or collected to answer the specific research question(s). Include discussion of misclassification bias, unmeasured confounding, missing data, and changing eligibility over time, as they pertain to the study being reported. | Discussion, paragraph 8 (unmeasured differences in health status and E value; first recorded epilepsy code; dose completion unknown and comparator crossover to the recombinant vaccine) and paragraph 9 (aggregate output prevents competing-risk and mediation analysis); Methods, Statistical analysis (missing values could not be imputed). |
| Discussion: interpretation | 20 | Give a cautious overall interpretation of results considering objectives, limitations, multiplicity of analyses, results from similar studies, and other relevant evidence. | Discussion, paragraphs 2 to 6 (potential mechanisms; supporting, ambiguous and contrary findings; mortality; comparison with the dementia and cardiovascular applications of the same design and with cohorts with product-level exposure) and paragraph 10 (conclusion: a candidate for prevention of late-onset epilepsy that needs replication; causality not established); multiplicity in Discussion, paragraph 9. | | |
| Discussion: generalisability | 21 | Discuss the generalisability (external validity) of the study results. | Discussion, paragraph 9 (matched population resembles the 2017 cohort); Methods, Statistical analysis (estimand: the population retained by | | |

| | | | | | |
|---|---|---|---|---|---|
| | | | matching approximates the 2017 cohort); Methods, Study design and data source (participating US healthcare organizations). | | |
| Other information: funding | 22 | Give the source of funding and the role of the funders for the present study and, if applicable, for the original study on which the present article is based. | Acknowledgements (this study received no specific funding). | | |
| Other information: accessibility of protocol, raw data, and programming code | | | | RECORD 22.1: Authors should provide information on how to access any supplemental information such as the study protocol, raw data, or programming code. | Data availability (final report and query specification on request; Source Data provided; protocol drafts available from the corresponding author); Code availability; native TriNetX exports of all analyses (available on request; Data availability); Methods, Analysis hierarchy (no analysis plan was registered before execution). |
